# Transferring Wastewater-Based Prediction Models Across Regions: Application to Confirmed and Hospitalized COVID-19 Cases

**DOI:** 10.64898/2026.12.23.26371387

**Authors:** Michio Murakami, Masaaki Kitajima, Naomi Sakon, Yasuaki Higashida, Atsuko Sakurai, Hiroki Yamaguchi, Ryo Watanabe, Ung-il Chung, Byung-Kwang Yoo

**Affiliations:** Center for Infectious Disease Education and Research (CiDER), The University of Osaka, Suita, Osaka, Japan; EIPM Center, The University of Osaka, Suita, Osaka, Japan; Research Center for Water Environment Technology, School of Engineering, The University of Tokyo, Bunkyo-ku, Tokyo, Japan; The University of Tokyo Pandemic Preparedness, Infection and Advanced Research Center (UTOPIA), The University of Tokyo, Minato-ku, Tokyo, Japan; Division of Microbiology, Osaka Institute of Public Health, Osaka, Osaka, Japan; Project Promotion Department, Sewerage & Rivers Bureau, City of Sapporo, Sapporo, Hokkaido, Japan; Center for Infectious Diseases, Hokkaido Institute of Public Health, Sapporo, Hokkaido, Japan; Graduate School of Health Innovation, Kanagawa University of Human Services, Kawasaki, Japan; Department of Bioengineering, Graduate School of Engineering, The University of Tokyo, Tokyo, Japan; Faculty of Human Sciences, School of Human Sciences, Waseda University, Tokorozawa City, Saitama, Japan

**Author notes:** Corresponding author: Byung-Kwang Yoo.

**Keywords:** Wastewater-based epidemiology, SARS-CoV-2, Model transferability, Sequential prediction, Hospitalization, Environmental surveillance, COVID-19

## Abstract

Wastewater surveillance enables timely estimation of infectious disease incidence, but differences in viral measurement methods and limited historical data challenge the transferability of prediction models across regions. This study evaluated a common model structure and developed transfer-based models for predicting confirmed and hospitalized COVID-19 cases using wastewater surveillance data from three regions in Japan: Hokkaido, Kanagawa, and Osaka. Multi-group simultaneous regression analyses were conducted using weekly data on confirmed cases (2023-W19 to 2026-W13) and hospitalized cases (2023-W39 to 2026-W13), wastewater SARS-CoV-2 RNA indicators from three consecutive weeks, and epidemic-wave dummy variables. Site-specific and transfer-based sequential models were then evaluated for near-real-time prediction. The regression models achieved *R²* values of 0.73–0.82 (root mean square error, 0.15–0.19) for confirmed cases and 0.56–0.75 (0.13–0.21) for hospitalized cases. Despite differences in viral measurement methods and indicators, regression coefficients for wastewater SARS-CoV-2 RNA indicators were generally similar across regions, whereas intercepts and epidemic-wave effects differed significantly. Sequential models enabled prediction before the corresponding clinical surveillance data were published. Transfer-based models, incorporating wastewater indicator coefficients from other regions and locally estimated wave-specific adjustments, outperformed models trained solely on local data in Hokkaido and Kanagawa during the early prediction period, but not in Osaka. These findings suggest that wastewater-based prediction models can be transferred across regions, potentially supporting and justifying the expansion of wastewater surveillance to additional regions where local training data are limited. Conceptually, this approach may also be applicable to emerging infectious disease outbreaks.

## 1. Introduction

Wastewater surveillance has proven useful for monitoring the spread of infectious diseases in communities and supporting public health decision-making (Kitajima et al., 2020; van der Drift et al., 2025). It is less affected by healthcare-seeking behavior and clinical testing practices, thereby providing a more representative picture of community infections (Clark and Maresso, 2026; Tiwari et al., 2024). It can also detect changes in infection trends before they are reflected in published clinical surveillance data (Ando et al., 2023). Furthermore, wastewater surveillance is less costly than clinical testing (Tiwari et al., 2024) and enables comprehensive monitoring of pathogens, including those not routinely covered by clinical testing (Boehm et al., 2023b). In particular, its early detection capability can support hospital bed capacity planning (Schenk et al., 2023). Additionally, disseminating wastewater surveillance information to the public can encourage infection prevention behaviors (Murakami et al., 2025).

An increasing number of studies have estimated the incidence of confirmed and hospitalized COVID-19 cases using wastewater surveillance (Li et al., 2023b; Torabi et al., 2023). However, the relationship between wastewater SARS-CoV-2 RNA concentrations and the incidence of confirmed and hospitalized COVID-19 cases has changed over time due to various factors, including changes in clinical testing practices and healthcare-seeking behavior (Boehm et al., 2023a; Maree et al., 2025; Murakami et al., 2026a). Previous studies have developed models to predict the incidence of confirmed and hospitalized COVID-19 cases by accounting for testing volume or differences across epidemic waves, but further empirical validation is needed (Boehm et al., 2023a; Murakami et al., 2026a). Moreover, a systematic review of wastewater surveillance for COVID-19 identified the transferability of prediction models across different geographical and epidemiological settings as an important challenge (Wang et al., 2026). This challenge includes difficulties arising from the lack of standardized methods for analyzing viruses in wastewater (McClary-Gutierrez et al., 2021).

Model transferability is also an important practical challenge for the broader implementation of wastewater surveillance. The extent of wastewater surveillance implementation varies considerably across countries (Benedetti et al., 2024). In particular, implementation remains limited in Japan and low- and middle-income countries, where further expansion is expected (Keshaviah et al., 2023; Yoo et al., 2025). However, regions newly implementing wastewater surveillance have limited historical data available for developing prediction models, making it difficult to predict the incidence of confirmed and hospitalized COVID-19 cases with sufficient accuracy during the initial implementation period (Daza-Torres et al., 2023; Murakami et al., 2024; Vaughan et al., 2023). The inability to fully utilize wastewater surveillance data immediately after implementation may constitute a barrier to expanding wastewater surveillance into new regions.

Thus, two major challenges remain in estimating the incidence of confirmed and hospitalized COVID-19 cases using wastewater surveillance. First, studies addressing the discrepancies between wastewater SARS-CoV-2 RNA concentrations and reported case numbers remain limited, and empirical investigations across multiple regions are needed. Second, it is necessary to examine whether prediction models established in one region can be applied to regions where wastewater surveillance has recently been introduced.

Accordingly, this study had two objectives. First, we evaluated a common model structure for estimating the incidence of confirmed and hospitalized COVID-19 cases across three regions using wastewater surveillance. We aimed to develop a practical model that could be applied despite differences in SARS-CoV-2 RNA measurement methods and indicators, account for discrepancies between wastewater SARS-CoV-2 RNA concentrations and reported case numbers, and enable sequential prediction. Second, we developed a model applicable to regions newly implementing wastewater surveillance by leveraging models established in other regions.

## 2. Methods

### 2.1. Incidence of confirmed and hospitalized COVID-19 cases

This study included three prefectures in Japan where wastewater surveillance was implemented: Hokkaido (approximately 83,400 km²; population, 4.98 million), Kanagawa (approximately 2,400 km²; population, 9.19 million), and Osaka (approximately 1,900 km²; population, 8.75 million) (Figure S1). The study period for confirmed COVID-19 cases was from week 19 of 2023 (2023-W19) to 2026-W13, following the reclassification of COVID-19 as a Category V infectious disease in Japan, the same category as seasonal influenza. For hospitalized COVID-19 cases, the study period was from 2023-W39, when hospitalization surveillance began, to 2026-W13. The outcomes were the weekly incidence of confirmed or hospitalized COVID-19 cases per sentinel healthcare facility. Publicly available data on confirmed cases were obtained for Hokkaido, Kanagawa, and Osaka, as well as City of Sapporo, where the wastewater treatment plants sampled in Hokkaido were located (City of Sapporo, 2026; Japan Institute for Health Security, 2026a). Data on hospitalized cases were obtained from publicly available sources for Hokkaido and Osaka (Hokkaido Infectious Disease Surveillance Center, 2026; Osaka Infectious Disease Surveillance Center, 2026) and directly from the prefectural government for Kanagawa. Publicly available hospitalization data for City of Sapporo were unavailable. In general, the weekly incidence of confirmed and hospitalized cases was published on Thursday of the following week.

The study period was divided into six epidemic waves: Wave 1 (2023-W19 to 2023-W45), Wave 2 (2023-W46 to 2024-W18), Wave 3 (2024-W19 to 2024-W45), Wave 4 (2024-W46 to 2025-W22), Wave 5 (2025-W23 to 2026-W1), and Wave 6 (2026-W2 to 2026-W13). The predominant SARS-CoV-2 lineages during each wave are presented in Table S1. Genomic surveillance data were obtained from previously published sources (GISAID, 2026; Japan Institute for Health Security, 2026b; Kanagawa Prefectural Institute of Public Health, 2026; Osaka Prefectural Government, 2026).

### 2.2. Wastewater sampling

In Hokkaido, wastewater samples were collected from three wastewater treatment plants covering five catchment areas in City of Sapporo, the prefectural capital (approximately 1,100 km²; population, 1.96 million). These treatment plants served approximately 1 million residents, corresponding to approximately 50% of the population of City of Sapporo and 20% of that of Hokkaido. In Kanagawa, two wastewater treatment plants serving approximately 1.8 million residents (approximately 20% of the prefectural population) were included. In Osaka, three wastewater treatment plants serving approximately 0.9 million residents (approximately 10% of the prefectural population) were included. The sewerage system in Osaka was combined, whereas those in Hokkaido and Kanagawa included both combined and separate sewer systems.

Untreated influent wastewater was collected at the treatment plants in all three regions. As described in the “Statistical analysis” section, wastewater viral measurements obtained up to four weeks before the observation week of confirmed or hospitalized cases were used for prediction. Therefore, wastewater data from 2023-W15 onward were included. However, wastewater viral measurements in Osaka began in 2023-W17, and data from earlier weeks were unavailable.

In Hokkaido, 24-hour composite wastewater samples were collected from each of the five catchment areas three times per week (15 samples in total per week) from 2023-W15 to 2023-W39 and once per week (five samples in total per week) from 2023-W40 to 2026-W13. In Kanagawa, grab samples were collected twice per week at 9:30 a.m. from each of the two wastewater treatment plants (four samples in total per week). In Osaka, grab samples were collected once per week from each of the three wastewater treatment plants, and equal volumes of the three samples were pooled for viral analysis. Wastewater samples were not collected during some weeks, including periods of extended holidays. The number of wastewater samples used for viral analysis in each week is presented in Table S2.

### 2.3. Wastewater viral analysis

For Hokkaido and Kanagawa, we used wastewater viral measurements reported by the respective local governments. SARS-CoV-2 RNA concentrations were measured in both regions, and pepper mild mottle virus (PMMoV) RNA concentrations were additionally measured in Kanagawa.

Wastewater viral RNA in Hokkaido and Kanagawa was quantified using the EPISENS-S method, as described previously (Ando et al., 2022). Briefly, influent wastewater was centrifuged, and RNA was extracted from the pellets. The extracted RNA was subjected to one-step reverse transcription and preamplification (RT-Preamp), followed by quantitative polymerase chain reaction (qPCR) to quantify SARS-CoV-2 and PMMoV RNA using previously reported primers and probes (Haramoto et al., 2013; U.S. Centers for Disease Control and Prevention, 2020). The theoretical limit of detection (tLOD) was 93 copies/L.

Wastewater viral analysis in Osaka was performed as described previously (Murakami et al., 2026b). Briefly, the procedure prior to RNA extraction was identical to that of the EPISENS-S method. RNA was extracted from wastewater solids using the AllPrep PowerFecal Pro DNA/RNA Kit (QIAGEN). One-step reverse transcription droplet digital PCR (RT-ddPCR) was used instead of RT-Preamp followed by qPCR. The tLOD was 500 copies/L.

In Hokkaido, SARS-CoV-2 RNA concentrations were adjusted for wastewater flow rates using the flow rates under dry-weather conditions and at the time of sampling. In Kanagawa, the ratio of SARS-CoV-2 RNA to PMMoV RNA concentrations was used. Both flow-rate adjustment and normalization to PMMoV RNA were intended to account for dilution by rainwater. In Osaka, PMMoV RNA measurements began in 2025-W14, limiting the number of samples for which normalization was possible. Therefore, unadjusted SARS-CoV-2 RNA concentrations were used in the analysis.

### 2.4. Statistical analysis

Wastewater viral measurements and the incidence of confirmed and hospitalized COVID-19 cases were aggregated by week and analyzed on a log_10_ scale. Log_10_ transformation was used for three reasons. First, wastewater viral concentrations are commonly interpreted on a log_10_ scale (U.S. Centers for Disease Control and Prevention, 2024). Second, wastewater SARS-CoV-2 RNA concentrations and the incidence of confirmed and hospitalized COVID-19 cases have been reported to approximately follow lognormal distributions (Murakami et al., 2024; Murakami et al., 2026c). Third, log_10_ transformation of both wastewater indicators and clinical outcomes allows differences in measurement methods and wastewater viral indicators to be represented by regression intercepts. It also enables differences in the ratios of clinical outcomes to wastewater indicators across epidemic waves to be accounted for using wave dummy variables, as described below (see Supplementary Materials).

Hereafter, the log_10_-transformed flow-adjusted SARS-CoV-2 RNA concentrations in Hokkaido, SARS-CoV-2 RNA/PMMoV RNA ratios in Kanagawa, and unadjusted SARS-CoV-2 RNA concentrations in Osaka are collectively referred to as wastewater SARS-CoV-2 RNA indicators. Among 1,006 wastewater samples analyzed in Hokkaido, SARS-CoV-2 RNA concentrations were below the tLOD in one sample (non-detection rate, 0.1%). In Kanagawa, 11 of 562 samples were below the tLOD (2.0%), whereas none of the 152 samples analyzed in Osaka were below the tLOD. PMMoV RNA was detected in all wastewater samples from Kanagawa. Because the non-detection rates were sufficiently low, values below the tLOD in Hokkaido and Kanagawa were replaced according to a previously reported method (Murakami et al., 2024). Specifically, distributions incorporating left-censored observations were estimated using log-transformed data, and values corresponding to half of the non-detection rate were calculated. Because the resulting values exceeded the tLOD, the tLOD was used as the replacement value. Weekly arithmetic means of the log_10_-transformed wastewater SARS-CoV-2 RNA indicators, equivalent to the logarithms of the geometric means of the original values, were then calculated. Temporal trends in wastewater SARS-CoV-2 RNA indicators and the incidence of confirmed and hospitalized COVID-19 cases in each region are shown in Figure 1 and Table S2.

**Figure 1.**
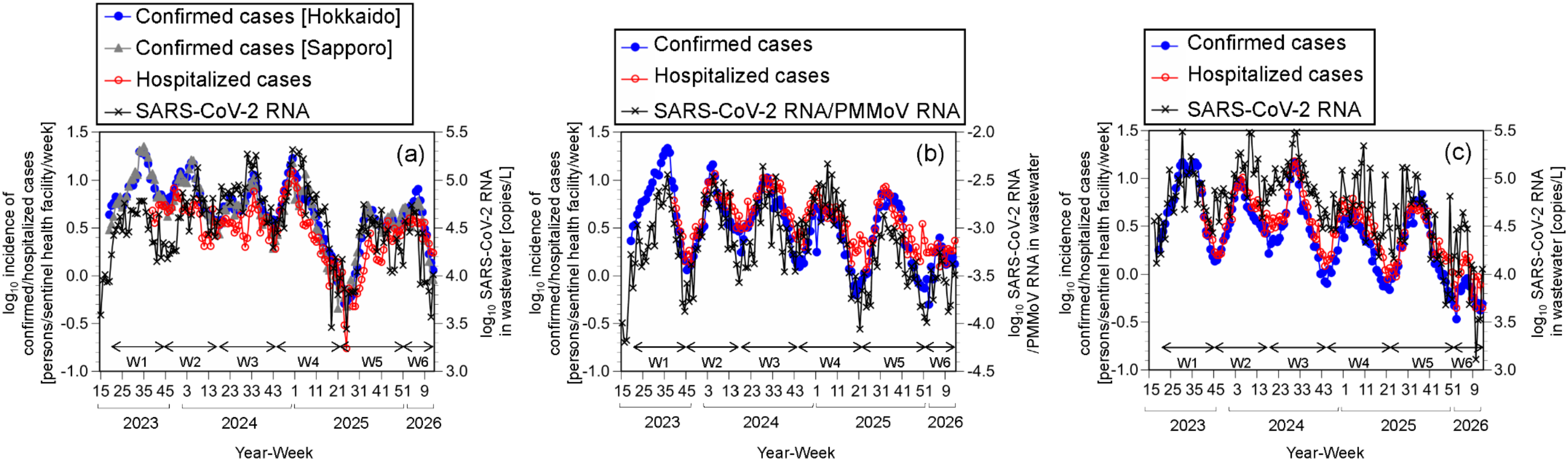
Temporal trends in the incidence of confirmed and hospitalized COVID-19 cases and SARS-CoV-2 RNA in wastewater. (a) Hokkaido; (b) Kanagawa; (c) Osaka. W denotes epidemic wave.

Regression analyses using maximum likelihood estimation were performed with the weekly incidence of confirmed and hospitalized COVID-19 cases as outcomes (Table 1). First, multi-group simultaneous multiple regression analysis was conducted to develop a common model structure applicable across the three regions by evaluating model performance and differences in unstandardized regression coefficients between regions.

**Table 1.** Description of the models.

| Model name | Model number | Outcomes | Independent variables | Notes |
|---|---|---|---|---|
| Multi-group regression model | Model 1 | Confirmed and hospitalized COVID-19 cases | Wastewater SARS-CoV-2 RNA indicator (same week; 1-week prior; 2-week prior); wave dummy variables | - |
|  | Model 2 | Same as Model 1 | Wastewater SARS-CoV-2 RNA indicator (same week; 1-week prior); wave dummy variables | The regression coefficient for the 2-week-prior wastewater indicator was fixed at zero. |
|  | Model 3 | Same as Model 1 | Wastewater SARS-CoV-2 RNA indicator (same week); wave dummy variables | The regression coefficients for the 1-week-prior and 2-week-prior wastewater indicators were fixed at zero. |
|  | Model S1a | Same as Model 1 | Wastewater SARS-CoV-2 RNA indicator (1-week prior; 2-week prior; 3-week prior); wave dummy variables | - |
|  | Model S1b | Same as Model 1 | Wastewater SARS-CoV-2 RNA indicator (2-week prior; 3-week prior; 4-week prior); wave dummy variables | - |
|  | Model S2 | Same as Model 1 | Same as Model 1 | Full information maximum likelihood estimation was used. |
|  | Model S3 | Same as Model 1 | Same as Model 1, plus temperature (same week) | - |
|  | Model S4 | Confirmed COVID-19 cases | Same as Model 1 | Data on confirmed COVID-19 cases in Sapporo were used instead of those for Hokkaido. |
| Site-specific sequential model (Wave 1 onward) | - | Same as Model 1 | Same as Model 1 | Predictions were generated sequentially using data from each region separately. |
| Site-specific sequential model (Wave 3 onward) | - | Same as Model 1 | Same as Model 1 | Predictions were generated sequentially using data from Wave 3 onward for each region separately. |
| Transfer-based sequential model (Model 1) | - | Same as Model 1 | Same as Model 1 | Predictions were generated sequentially for each target region using wastewater regression coefficients transferred from the other two regions and locally estimated wave-specific adjustments that also accounted for the target region’s intercept. |
| Transfer-based sequential model (Model 2) | - | Same as Model 1 | Same as Model 2 | - |

In Model 1, wastewater SARS-CoV-2 RNA indicators from the same week as the clinical outcomes and from one and two weeks earlier, together with epidemic-wave dummy variables, were included as explanatory variables. When wastewater SARS-CoV-2 RNA indicators were missing for a given week, the values from the preceding week were carried forward. This approach was adopted as a practical method of handling missing data. Indicators from three consecutive weeks were included because previous research had demonstrated their usefulness for predicting infections (Murakami et al., 2026b; Murakami et al., 2026c).

Model 2 was derived from Model 1 by fixing the regression coefficient for the wastewater indicator from two weeks earlier to zero. Model 3 was derived from Model 2 by additionally fixing the coefficient for the indicator from one week earlier to zero. Chi-square difference tests were performed between Models 1 and 2 and between Models 2 and 3 to evaluate whether reducing the number of wastewater indicators significantly worsened model fit and thereby assess the usefulness of incorporating indicators from multiple weeks.

Because hospitalization surveillance data became available only from 2023-W39, during Wave 1 (defined as 2023-W19 to 2023-W45, based on the confirmed cases), Wave 2, during which the predominant SARS-CoV-2 lineages were similar across the three regions (Table S1), was selected as the reference category for the epidemic-wave dummy variables. These dummy variables allow the ratios of confirmed or hospitalized cases to wastewater SARS-CoV-2 RNA indicators to differ across epidemic waves, thereby accounting for systematic changes associated with factors such as clinical testing practices and healthcare-seeking behavior (Boehm et al., 2023a; Maree et al., 2025; Murakami et al., 2026a). This approach assumes that these ratios remain constant within each epidemic wave. However, a previous study reported that prediction accuracy was similar whether epidemic-wave dummy variables or the proportions of individual SARS-CoV-2 sublineages in wastewater were used (Murakami et al., 2026c). When the unstandardized regression coefficient for a wave dummy variable is denoted by *b*, the factor (10^b^) represents the multiplicative difference in the number of cases relative to Wave 2 (see Supplementary Materials). Differences in unstandardized regression coefficients between regions were tested with Bonferroni correction. The 95% confidence intervals for *R²* were calculated using 1,000 bootstrap replicates.

Several sensitivity analyses were subsequently performed. First, Model S1a included wastewater SARS-CoV-2 RNA indicators from one, two, and three weeks before the observation week, together with epidemic-wave dummy variables. Model S1b included indicators from two, three, and four weeks before the observation week, together with the same dummy variables. These models were examined to assess the possibility of earlier estimation using wastewater indicators collected before the observation week of the clinical outcomes. Because wastewater measurements in Osaka began in 2023-W17, the values for 2023-W15 and 2023-W16 were substituted with those from 2023-W17. Model S2 included the same explanatory variables as Model 1 but used full information maximum likelihood (FIML) estimation to handle missing wastewater indicators. As described above, wastewater measurements were unavailable for some weeks. Because listwise deletion may introduce bias depending on the missing-data mechanism, imputation methods and FIML are considered useful alternatives (Little and Rubin, 2019). Model S2 was used to evaluate the robustness of Model 1, in which missing values were replaced with those from the preceding week. Model S3 additionally included mean ambient temperature during the same week as the observed clinical outcomes. Ambient temperature was considered because previous studies suggested that accounting for temperature-dependent viral decay in wastewater may improve estimation (Burnet et al., 2023; Li et al., 2023b). Mean ambient temperatures recorded by meteorological stations in the Ishikari region of Hokkaido, Kanagawa, and Osaka were used (Japan Meteorological Agency, 2026).

In Model S4, the incidence of confirmed COVID-19 cases in City of Sapporo was used instead of that in Hokkaido. Because hospitalization data for City of Sapporo were (where all of wastewater samples in Hokkaido were collected) unavailable, Model S4 was applied only to confirmed cases. Based on the results of the multi-group simultaneous regression analyses, site-specific sequential models were developed using the same outcomes and explanatory variables as Model 1. These analyses aimed to predict the incidence of confirmed and hospitalized COVID-19 cases before the corresponding clinical surveillance data were published in the following week. Wastewater viral measurements can theoretically be obtained within one or two days after sampling, whereas the corresponding clinical surveillance data are published in the following week or later. Sequential prediction using available wastewater and clinical data has been reported previously (Alhassan et al., 2026; Joseph-Duran et al., 2022; Li et al., 2023a).

First, unstandardized regression coefficients were estimated using data up to the end of Wave 2 as the initial training dataset. The wastewater indicators and clinical outcome datasets were subsequently updated each week, and predictions were generated sequentially. This approach was designated the site-specific sequential model (Wave 1 onward). For comparison with the transfer-based sequential models described below, a second site-specific model was developed using only data from Wave 3 onward, excluding data from Waves 1 and 2, designated the site-specific sequential model (Wave 3 onward).

Finally, transfer-based sequential models were developed using two specifications corresponding to Models 1 and 2. In these models, unstandardized regression coefficients obtained by applying site-specific sequential models to two source regions were transferred to the wastewater SARS-CoV-2 RNA indicators in a third, target region. The predictions obtained using the coefficients from the two source regions were averaged. Locally estimated wave-specific adjustments, incorporating the intercept and differences in outcome levels across epidemic waves, were then added based on sequential estimation using data from the target region. This procedure was used to predict the incidence of confirmed and hospitalized COVID-19 cases before the corresponding clinical surveillance data were published in the following week in the target region (see Supplementary Materials).

This analysis simulated a situation in which wastewater surveillance was newly implemented in a third region after models had already been established in two other regions. It was assumed that wastewater SARS-CoV-2 RNA indicators in the target region were available from Wave 3 onward. Each of the three regions was treated in turn as the target region, resulting in three model-transfer scenarios.

For both site-specific and transfer-based sequential models, predictions were not generated during the first five weeks of Wave 3 (2024-W19 to 2024-W23) or the first two weeks of each subsequent wave (Wave 4: 2024-W46 and 2024-W47; Wave 5: 2025-W23 and 2025-W24; Wave 6: 2026-W2 and 2026-W3). These periods were excluded to allow the unstandardized regression coefficients and wave dummy-variable coefficients to stabilize. Prediction accuracy was evaluated using the correlation coefficient *R* and root mean squared error (RMSE). *R* was calculated from 2024-W33 onward, after at least 10 weekly predictions had become available. Both *R* and RMSE were calculated sequentially.

All analyses were performed using SPSS Amos and the R package NADA (Lee, 2022; R Core Team, 2025). Statistical significance was set at *P* < 0.05.

### 2.5. Ethics

This study was approved by the Ethics Committee of Kanagawa University of Human Services (SHI No. 174).

## 3. Results

### 3.1. Multi-group simultaneous regression analysis

For confirmed COVID-19 cases, Model 1 yielded *R²* values of 0.73, 0.82, and 0.77 and RMSE values of 0.17, 0.15, and 0.19 in Hokkaido, Kanagawa, and Osaka, respectively (Table 2 and Figure 2). Chi-square difference tests showed significant differences between Models 1 and 2 and between Models 2 and 3, indicating that reducing the number of weekly wastewater SARS-CoV-2 RNA indicators worsened model fit (Table 2). The adjusted *R²* values for Models 1, 2, and 3 were 0.71, 0.71, and 0.67 in Hokkaido; 0.81, 0.80, and 0.73 in Kanagawa; and 0.76, 0.72, and 0.63 in Osaka, respectively. The decrease was particularly pronounced in Osaka.

**Figure 2.**
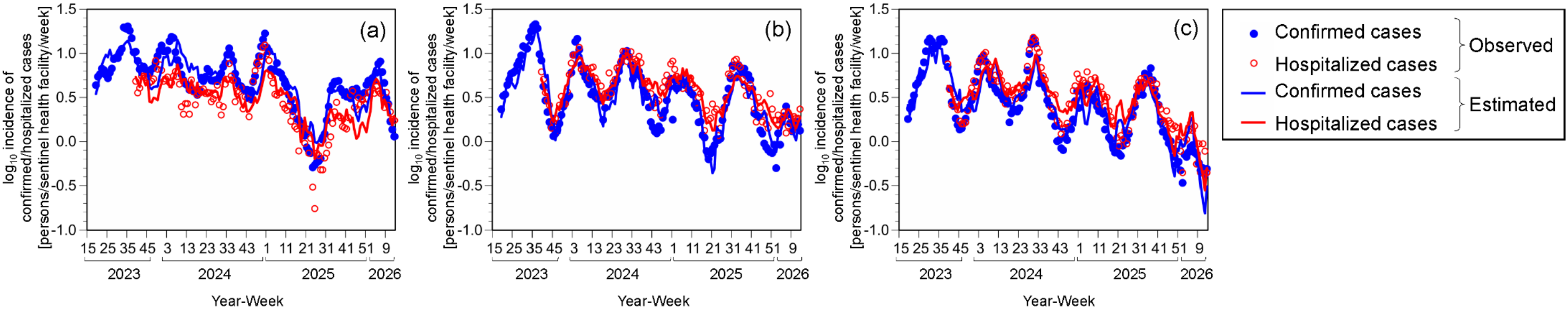
Comparison of observed and estimated values using the multi-group regression model (Model 1). (a) Hokkaido; (b) Kanagawa; (c) Osaka. Root mean square errors for confirmed and hospitalized COVID-19 cases, respectively, were 0.17 and 0.210 in Hokkaido, 0.15 and 0.13 in Kanagawa, and 0.19 and 0.17 in Osaka.

**Table 2.** Unstandardized regression coefficients (95% confidence intervals) for the incidence of confirmed COVID-19 cases (Models 1–3).

|  | Model 1 |  |  | Model 2 |  |  | Model 3 |  |  |
|  | Hokkaido | Kanagawa | Osaka | Hokkaido | Kanagawa | Osaka | Hokkaido | Kanagawa | Osaka |
|---|---|---|---|---|---|---|---|---|---|
| Intercept | −2.49<br>(−2.95–−2.03)<sup>b</sup> | 3.12<br>(2.88–3.36)<sup>c</sup> | −4.09<br>(−4.68–−3.49)<sup>a</sup> | −2.32<br>(−2.76–−1.87)<sup>b</sup> | 3.02<br>(2.78–3.26)<sup>c</sup> | −3.50<br>(−4.10–−2.90)<sup>a</sup> | −1.93<br>(−2.37–−1.49)<sup>a</sup> | 2.70<br>(2.44–2.95)<sup>b</sup> | −2.41<br>(−3.01–−1.82)<sup>a</sup> |
| Wastewater SARS-CoV-2 RNA indicator (same week) | 0.35<br>(0.22–0.48) | 0.42<br>(0.32–0.52) | 0.35<br>(0.24–0.46) | 0.38<br>(0.25–0.51) | 0.46<br>(0.37–0.56) | 0.41<br>(0.29–0.52) | 0.61<br>(0.51–0.70) | 0.69<br>(0.61–0.78) | 0.60<br>(0.48–0.72) |
| Wastewater SARS-CoV-2 RNA indicator (1-week prior) | 0.22<br>(0.07–0.37) | 0.27<br>(0.16–0.37) | 0.31<br>(0.19–0.42) | 0.31<br>(0.18–0.44) | 0.34<br>(0.24–0.43) | 0.41<br>(0.30–0.53) | - | - | - |
| Wastewater SARS-CoV-2 RNA indicator (2-week prior) | 0.15<br>(0.02–0.29) | 0.15<br>(0.05–0.24) | 0.29<br>(0.18–0.40) | - | - | - | - | - | - |
| Wave 1 | 0.15<br>(0.06–0.24)<sup>a</sup> | 0.26<br>(0.18–0.34)<sup>a, b</sup> | 0.34<br>(0.23–0.44)<sup>b</sup> | 0.15<br>(0.05–0.24) | 0.25<br>(0.17–0.34) | 0.32<br>(0.20–0.43) | 0.14<br>(0.03–0.24) | 0.24<br>(0.14–0.34) | 0.27<br>(0.14–0.40) |
| Wave 3 | −0.31<br>(−0.40–−0.21)<sup>a</sup> | 0.06<br>(−0.03–0.14)<sup>b</sup> | −0.09<br>(−0.19–0.02)<sup>b</sup> | −0.30<br>(−0.39–−0.20)<sup>a</sup> | 0.05<br>(−0.03–0.14)<sup>b</sup> | −0.08<br>(−0.19–0.03)<sup>b</sup> | −0.27<br>(−0.37–−0.16)<sup>a</sup> | 0.05<br>(−0.05–0.15)<sup>b</sup> | −0.07<br>(−0.20–0.06)<sup>a, b</sup> |
| Wave 4 | −0.31<br>(−0.40–−0.22)<sup>a</sup> | −0.26<br>(−0.34–−0.18)<sup>a</sup> | −0.08<br>(−0.18–0.03)<sup>b</sup> | −0.30<br>(−0.39–−0.21)<sup>a</sup> | −0.25<br>(−0.34–−0.17)<sup>a, b</sup> | −0.10<br>(−0.22–0.01)<sup>b</sup> | −0.28<br>(−0.38–−0.18) | −0.25<br>(−0.34–−0.15) | −0.16<br>(−0.28–−0.03) |
| Wave 5 | −0.23<br>(−0.32–−0.13)<sup>a</sup> | 0.08<br>(−0.01–0.16)<sup>b</sup> | 0.12<br>(0.00–0.23)<sup>b</sup> | −0.24<br>(−0.34–−0.15)<sup>a</sup> | 0.07<br>(−0.02–0.16)<sup>b</sup> | 0.07<br>(−0.05–0.19)<sup>b</sup> | −0.27<br>(−0.38–−0.17)<sup>a</sup> | 0.03<br>(−0.07–0.13)<sup>b</sup> | −0.04<br>(−0.17–0.10)<sup>b</sup> |
| Wave 6 | −0.05<br>(−0.17–0.08) | 0.05<br>(−0.06–0.16) | 0.08<br>(−0.09–0.24) | −0.04<br>(−0.17–0.08) | 0.02<br>(−0.09–0.14) | −0.01<br>(−0.19–0.17) | −0.06<br>(−0.19–0.08) | −0.04<br>(−0.18–0.09) | −0.20<br>(−0.40–−0.00) |
| *R*<sup>2</sup> | 0.73<br>(0.66–0.81) | 0.82<br>(0.77–0.87) | 0.77<br>(0.74–0.83) | 0.72<br>(0.65–0.80) | 0.81<br>(0.76–0.86) | 0.74<br>(0.69–0.80) | 0.68<br>(0.61–0.77) | 0.74<br>(0.67–0.82) | 0.65<br>(0.58–0.73) |
| Adjusted *R*<sup>2</sup> | 0.71 | 0.81 | 0.76 | 0.71 | 0.80 | 0.72 | 0.67 | 0.73 | 0.63 |
| Δ*χ*<sup>2</sup> | - |  |  | 38.09 |  |  | 106.48 |  |  |
| *P* | - |  |  | < 0.001 |  |  | < 0.001 |  |  |

<sup>a-c</sup> Different letters indicate statistically significant differences between regions within each model after Bonferroni correction (*P* < 0.05/3).

For hospitalized COVID-19 cases, Model 1 yielded *R²* values of 0.56, 0.75, and 0.71 and RMSE values of 0.21, 0.13, and 0.17 in Hokkaido, Kanagawa, and Osaka, respectively (Table 3 and Figure 2). Chi-square difference tests between Models 1 and 2 and between Models 2 and 3 were also significant. The adjusted *R²* values for Models 1, 2, and 3 were similar in Hokkaido (0.53, 0.53, and 0.52), whereas they decreased with the reduction in weekly wastewater indicators in Kanagawa (0.73, 0.71, and 0.66) and Osaka (0.69, 0.64, and 0.56).

**Table 3.** Unstandardized regression coefficients (95% confidence intervals) for the incidence of hospitalized COVID-19 cases.

|  | Model 1 |  |  | Model 2 |  |  | Model 3 |  |  |
|  | Hokkaido | Kanagawa | Osaka | Hokkaido | Kanagawa | Osaka | Hokkaido | Kanagawa | Osaka |
|---|---|---|---|---|---|---|---|---|---|
| Intercept | −1.60<br>(−2.19–−1.02)<sup>b</sup> | 2.34<br>(2.12–2.56)<sup>c</sup> | −3.07<br>(−3.66–−2.47)<sup>a</sup> | −1.67<br>(−2.22–−1.12)<sup>a</sup> | 2.23<br>(2.01–2.45)<sup>b</sup> | −2.47<br>(−3.07–−1.87)<sup>a</sup> | −1.45<br>(−1.97–−0.93)<sup>a</sup> | 1.99<br>(1.77–2.22)<sup>b</sup> | −1.62<br>(−2.19–−1.05)<sup>a</sup> |
| Wastewater SARS-CoV-2 RNA indicator (same week) | 0.35<br>(0.19–0.51) | 0.23<br>(0.14–0.31) | 0.26<br>(0.15–0.37) | 0.34<br>(0.18–0.49) | 0.28<br>(0.19–0.36) | 0.31<br>(0.19–0.43) | 0.45<br>(0.34–0.56) | 0.43<br>(0.36–0.50) | 0.46<br>(0.35–0.57) |
| Wastewater SARS-CoV-2 RNA indicator (1-week prior) | 0.20<br>(0.01–0.38) | 0.17<br>(0.08–0.26) | 0.21<br>(0.10–0.33) | 0.17<br>(0.01–0.33) | 0.23<br>(0.15–0.32) | 0.32<br>(0.20–0.44) | - | - | - |
| Wastewater SARS-CoV-2 RNA indicator (2-week prior) | −0.06<br>(−0.22–0.11)<sup>a</sup> | 0.15<br>(0.06–0.24)<sup>a, b</sup> | 0.28<br>(0.17–0.39)<sup>b</sup> | - | - | - | - | - | - |
| Wave 1 | 0.17<br>(−0.00–0.35)<sup>b</sup> | −0.09<br>(−0.20–0.02)<sup>a</sup> | 0.04<br>(−0.11–0.19)<sup>a, b</sup> | 0.17<br>(−0.00–0.35) | −0.06<br>(−0.18–0.05) | 0.02<br>(−0.15–0.18) | 0.17<br>(−0.01–0.35) | −0.06<br>(−0.19–0.06) | −0.03<br>(−0.21–0.15) |
| Wave 3 | −0.22<br>(−0.34–−0.10)<sup>a</sup> | 0.08<br>(0.01–0.15)<sup>b</sup> | −0.04<br>(−0.13–0.06)<sup>a, b</sup> | −0.22<br>(−0.34–−0.11)<sup>a</sup> | 0.08<br>(0.01–0.15)<sup>b</sup> | −0.03<br>(−0.13–0.07)<sup>b</sup> | −0.21<br>(−0.33–−0.09)<sup>a</sup> | 0.07<br>(−0.01–0.15)<sup>b</sup> | −0.03<br>(−0.14–0.09)<sup>a, b</sup> |
| Wave 4 | −0.19<br>(−0.30–−0.07) | −0.14<br>(−0.21–−0.07) | −0.02<br>(−0.11–0.08) | −0.19<br>(−0.30–−0.08) | −0.13<br>(−0.20–−0.06) | −0.04<br>(−0.15–0.07) | −0.18<br>(−0.29–−0.07) | −0.12<br>(−0.20–−0.04) | −0.08<br>(−0.20–0.03) |
| Wave 5 | −0.31<br>(−0.43–−0.19)<sup>a</sup> | −0.00<br>(−0.08–0.07)<sup>b</sup> | 0.04<br>(−0.07–0.14)<sup>b</sup> | −0.30<br>(−0.42–−0.19)<sup>a</sup> | −0.01<br>(−0.09–0.06)<sup>b</sup> | −0.01<br>(−0.13–0.10)<sup>b</sup> | −0.32<br>(−0.44–−0.20)<sup>a</sup> | −0.04<br>(−0.12–0.04)<sup>b</sup> | −0.10<br>(−0.22–0.03)<sup>b</sup> |
| Wave 6 | 0.02<br>(−0.13–0.16) | −0.14<br>(−0.24–−0.04) | −0.02<br>(−0.19–0.14) | 0.02<br>(−0.13–0.16) | −0.17<br>(−0.27–−0.07) | −0.11<br>(−0.29–0.06) | 0.01<br>(−0.14–0.16) | −0.21<br>(−0.32–−0.11) | −0.26<br>(−0.44–−0.08) |
| *R*<sup>2</sup> | 0.56<br>(0.45–0.68) | 0.75<br>(0.71–0.82) | 0.71<br>(0.66–0.80) | 0.56<br>(0.44–0.68) | 0.73<br>(0.67–0.80) | 0.66<br>(0.58–0.76) | 0.55<br>(0.42–0.67) | 0.67<br>(0.60–0.76) | 0.58<br>(0.48–0.70) |
| Adjusted *R*<sup>2</sup> | 0.53 | 0.73 | 0.69 | 0.53 | 0.71 | 0.64 | 0.52 | 0.66 | 0.56 |
| Δ*χ*<sup>2</sup> | - |  |  | 33.52 |  |  | 55.93 |  |  |
| *P* | - |  |  | < 0.001 |  |  | < 0.001 |  |  |

<sup>a-c</sup> Different letters indicate statistically significant differences between regions within each model after Bonferroni correction (*P* < 0.05/3).

For confirmed COVID-19 cases in Model 1, the intercepts differed significantly among the three regions, whereas the unstandardized regression coefficients for wastewater SARS-CoV-2 RNA indicators did not differ significantly between regions at any of the three weekly lags. All three wastewater indicators had significantly positive coefficients in each region, with the largest coefficient observed for the same-week indicator.

For the epidemic-wave dummy variables (reference: Wave 2), the coefficients for Wave 1 were significantly positive in all three regions. In contrast, the coefficients were significantly negative for Waves 3–5 in Hokkaido and Wave 4 in Kanagawa, whereas the coefficient for Wave 5 was significantly positive in Osaka. Significant regional differences in the coefficients were observed for Waves 1 and 3–5. Specifically, the coefficients in Hokkaido were significantly lower than that in Osaka for Wave 1 and those in Kanagawa and Osaka for Waves 3 and 5, whereas the coefficient in Osaka was significantly higher than those in Hokkaido and Kanagawa for Wave 4.

For hospitalized COVID-19 cases in Model 1, the intercepts also differed significantly among the three regions. The unstandardized regression coefficients for wastewater SARS-CoV-2 RNA indicators were significantly positive for all three weekly indicators in each region, except for the indicator from two weeks earlier in Hokkaido. The coefficient for this indicator in Hokkaido was significantly smaller than that in Osaka.

For the epidemic-wave dummy variables, significantly negative coefficients were observed for Waves 3–5 in Hokkaido and Waves 4 and 6 in Kanagawa, whereas the coefficient for Wave 3 in Kanagawa was significantly positive. The coefficient for Wave 1 in Hokkaido was significantly higher than that in Kanagawa. Conversely, the coefficient for Wave 3 in Hokkaido was significantly lower than that in Kanagawa, and the coefficient for Wave 5 in Hokkaido was significantly lower than those in both Kanagawa and Osaka.

In the sensitivity analyses, the *R²* values for confirmed COVID-19 cases were 0.68, 0.73, and 0.74 for Model S1a and 0.61, 0.63, and 0.68 for Model S1b in Hokkaido, Kanagawa, and Osaka, respectively. For hospitalized cases, the corresponding *R²* values were 0.50, 0.71, and 0.69 for Model S1a and 0.43, 0.65, and 0.66 for Model S1b. All these values were lower than those obtained with Model 1 (Tables S3 and S4).

Model S2 showed no substantial differences from Model 1 in either *R²* or unstandardized regression coefficients for confirmed or hospitalized COVID-19 cases (Tables S5 and S6).

In Model S3, the *R²* values for confirmed cases in Hokkaido and Kanagawa increased slightly to 0.77 and 0.86, respectively, with corresponding adjusted *R²* values of 0.75 and 0.85. However, the unstandardized regression coefficient for ambient temperature was significantly negative in Hokkaido and significantly positive in Kanagawa and Osaka (Table S5). For hospitalized cases, Model S3 similarly improved *R²* and adjusted *R²* in Hokkaido compared with Model 1, but the coefficient for ambient temperature was significantly negative in Hokkaido and significantly positive in Kanagawa (Table S6).

Model S4, which used the incidence of confirmed COVID-19 cases in City of Sapporo as the outcome, showed no substantial differences in *R²* or unstandardized regression coefficients compared with Model 1 using the incidence of confirmed cases in Hokkaido (Table S5).

### 3.2. Site-specific and transfer-based sequential models

Figure 3 presents the predictions obtained using the site-specific and transfer-based sequential models alongside the observed values. Figure 4 shows the sequential changes in the correlation coefficient *R* and RMSE calculated using data accumulated through each week.

**Figure 3.**
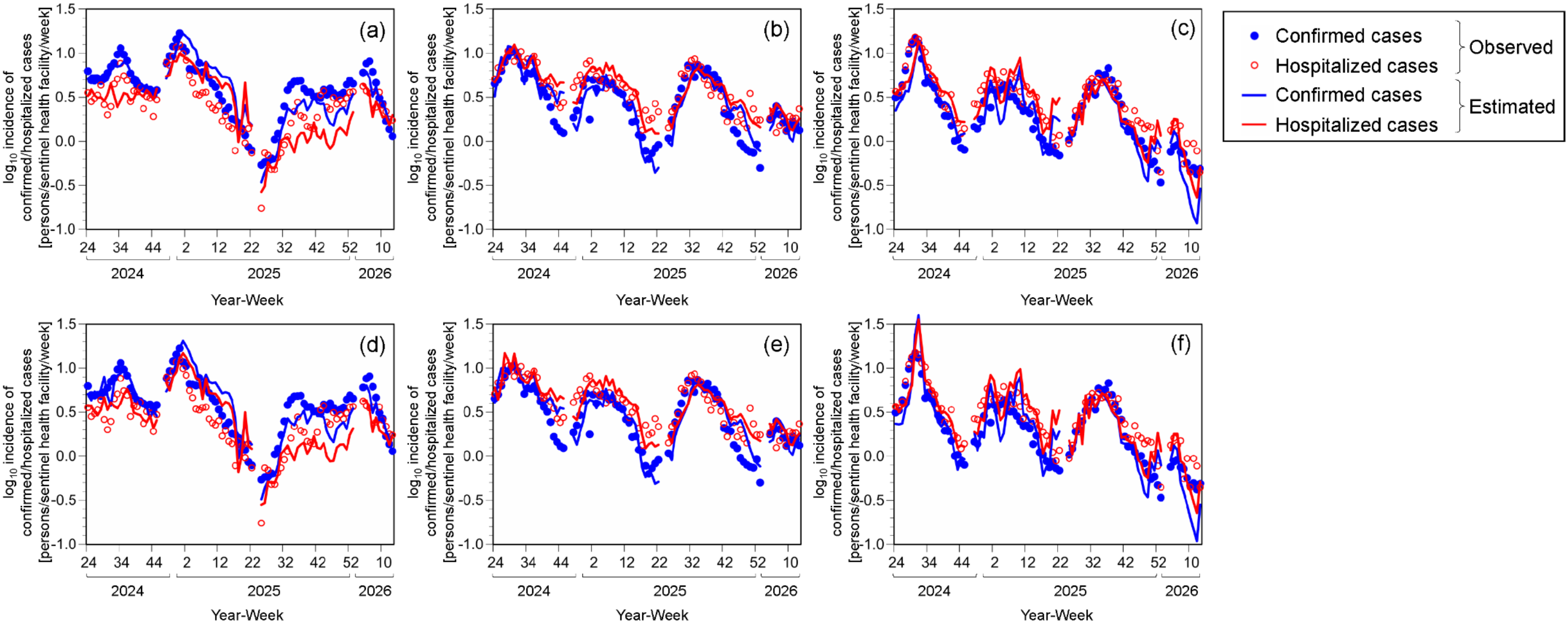
Comparison of observed and estimated values using the site-specific sequential and transfer-based sequential models. (a–c) Site-specific sequential model (Wave 1 onward): (a) Hokkaido, (b) Kanagawa, and (c) Osaka; (d–f) site-specific sequential model (Wave 3 onward): (d) Hokkaido, (e) Kanagawa, and (f) Osaka; (g–i) transfer-based sequential model (Model 1): (g) Hokkaido, (h) Kanagawa, and (i) Osaka; (j–l) transfer-based sequential model (Model 2): (j) Hokkaido, (k) Kanagawa, and (l) Osaka.

**Figure 4.**
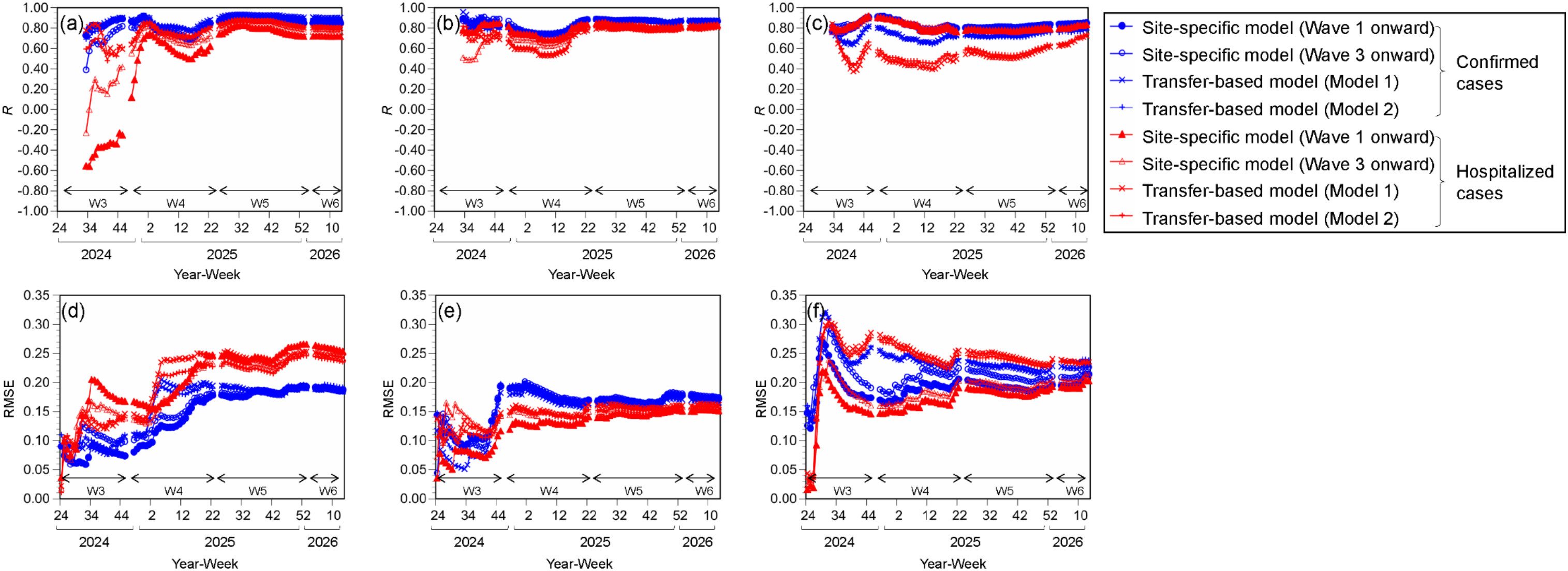
Comparison of *R* and root mean square error (RMSE) between the site-specific sequential and transfer-based sequential models. (a–c) *R* and (d–f) RMSE: (a, d) Hokkaido; (b, e) Kanagawa; (c, f) Osaka. W denotes epidemic wave.

During Wave 3, in the early stage of sequential prediction, *R* and RMSE differed between the site-specific sequential models (Wave 1 onward and Wave 3 onward). However, their performance generally converged thereafter. The two transfer-based sequential models (Models 1 and 2) showed no substantial differences in performance.

As the epidemic waves progressed, all models generally achieved higher *R* values, and RMSE values became more stable. By 2026-W13, *R* ranged from 0.78 to 0.90 for confirmed cases and from 0.72 to 0.84 for hospitalized cases, whereas RMSE ranged from 0.17 to 0.24 for confirmed cases and from 0.15 to 0.25 for hospitalized cases.

During Wave 3, the transfer-based sequential models (Models 1 and 2) showed higher *R* values and lower RMSE values than the site-specific sequential model (Wave 3 onward) in Hokkaido and Kanagawa. In contrast, the transfer-based sequential models showed lower *R* values and higher RMSE values in Osaka.

## 4. Discussion

### 4.1. Insights into the relationship between wastewater SARS-CoV-2 RNA indicators and the incidence of confirmed and hospitalized COVID-19 cases

This study demonstrated that the incidence of confirmed and hospitalized COVID-19 cases could be predicted using wastewater SARS-CoV-2 RNA indicators in three regions. Using wastewater indicators from the same week and the preceding two weeks, Model 1 achieved *R²* values of 0.73–0.82 (RMSE: 0.15–0.19) for confirmed cases and 0.56–0.75 (RMSE: 0.13–0.21) for hospitalized cases, indicating substantial explanatory power. Even when wastewater indicators from one to three weeks earlier or two to four weeks earlier were used (Models S1a and S1b), *R²* exceeded 0.60, except for hospitalized cases in Hokkaido.

Among the three regions, *R²* was relatively low for hospitalized cases in Hokkaido, whereas it remained sufficiently high for confirmed cases. Replacing the incidence of confirmed cases in Hokkaido with that in City of Sapporo, where the wastewater treatment plants were located, did not substantially change *R²* or the unstandardized regression coefficients (Model S4). One possible explanation for the lower *R²* for hospitalized cases in Hokkaido is that its large geographical area encompasses populations with different age distributions, which may result in regional differences in hospitalization rates among infected individuals.

Comparisons among Models 1–3 showed that incorporating wastewater SARS-CoV-2 RNA indicators from three consecutive weeks improved *R²* compared with using indicators from one or two weeks, particularly for both confirmed and hospitalized cases in Osaka. In Model 1, all wastewater indicators had significantly positive unstandardized regression coefficients, except for the indicator from two weeks earlier for hospitalized cases in Hokkaido. A previous study reported that using the geometric mean of SARS-CoV-2 RNA indicators from multiple wastewater samples collected within the same week reduced measurement variability and strengthened correlations with the incidence of confirmed cases in the corresponding region (Chan et al., 2023; Murakami et al., 2024). Similarly, another study reported that incorporating wastewater influenza virus concentrations from three consecutive weeks as explanatory variables provided stronger estimates of influenza incidence than using measurements from one or two weeks (Murakami et al., 2026b). The present findings are consistent with these observations. In Hokkaido and Kanagawa, at least four wastewater samples were generally analyzed each week, whereas in Osaka, samples collected from three wastewater treatment plants were pooled and analyzed once per week. The particularly pronounced improvement obtained by incorporating three weeks of wastewater indicators in Osaka may reflect a reduction in the influence of measurement error associated with weekly single measurements.

The sensitivity analysis using FIML estimation (Model S2) produced results consistent with those of Model 1, supporting the use of the preceding week’s value to replace missing wastewater indicators in Model 1.

Including ambient temperature in Model S3 improved *R²* for confirmed and hospitalized cases, but the unstandardized regression coefficients for temperature differed across regions. Previous studies have reported that viral RNA in wastewater decays more rapidly at higher water temperatures and have suggested that ambient temperature may be useful for accounting for this effect (Burnet et al., 2023; Li et al., 2023b). However, the present findings did not provide a consistent explanation for the role of ambient temperature in adjusting wastewater viral concentrations. The improvements in *R²* may instead reflect regional differences in infection dynamics or seasonal changes in healthcare-seeking behavior that were not fully captured by wastewater SARS-CoV-2 RNA indicators.

A major strength of this study is that it demonstrated the applicability of a common model structure across regions with different viral measurement methods and indicators. In Model 1, the unstandardized regression coefficients for wastewater SARS-CoV-2 RNA indicators did not differ significantly among the three regions, except for the indicator from two weeks earlier for hospitalized cases. As described in the “Statistical analysis” section, differences in measurement methods and wastewater viral indicators can be reflected in the unstandardized regression intercepts. Consistent with this, the intercepts in Model 1 differed significantly among the three regions.

Furthermore, the unstandardized coefficients for epidemic-wave dummy variables generally tended to be higher for Wave 1 and lower for Waves 3–6 relative to Wave 2 for both confirmed and hospitalized cases, although regional differences were also observed. These findings suggest that the incidence of confirmed and hospitalized COVID-19 cases relative to wastewater SARS-CoV-2 RNA indicators tended to decline over time, consistent with previous studies (Murakami et al., 2026a; Murakami et al., 2026c). A previous study suggested that such temporal changes may be associated with changes in healthcare-seeking behavior, clinical testing practices, circulating SARS-CoV-2 lineages, and disease severity resulting from acquired immunity (Murakami et al., 2026c). In the present study, significant regional differences in wave dummy-variable coefficients were observed not only during the wave in which the predominant SARS-CoV-2 lineages differed across regions (Wave 5) but also during waves in which the predominant SARS-CoV-2 lineages were similar across regions (Waves 1, 3, and 4). This suggests that regional differences in the incidence of confirmed and hospitalized cases relative to wastewater SARS-CoV-2 RNA indicators cannot be explained solely by differences in circulating lineages but likely reflect multiple other interacting factors. Our findings demonstrate that epidemic-wave dummy variables can account for these temporal and spatial differences in the relationships between wastewater indicators and clinical outcomes.

The analyses using site-specific and transfer-based sequential models demonstrated that both approaches could predict the incidence of confirmed and hospitalized COVID-19 cases when sufficient training data were available. In particular, the site-specific sequential model (Wave 3 onward) showed relatively poor prediction performance when the available training dataset was small, but its performance improved as additional data accumulated. This finding is consistent with previous studies (Murakami et al., 2024; Vaughan et al., 2023).

The differences in *R* and RMSE between Models 1 and 2 of the transfer-based sequential approach were small. Because transfer-based sequential models use unstandardized regression coefficients for wastewater SARS-CoV-2 RNA indicators estimated in two other regions, they assume that these coefficients are sufficiently similar across all three regions. Although the multi-group regression analysis (Model 1) identified a significant regional difference in the coefficient for the wastewater indicator from two weeks earlier for hospitalized cases, this difference did not result in substantial differences in prediction performance between the two transfer-based sequential models (based on Models 1 and 2).

As demonstrated by the multi-group regression analysis, the intercepts and epidemic-wave dummy-variable coefficients differed among the three regions. Nevertheless, incorporating locally estimated wave-specific adjustments appears to have enabled the transfer-based sequential models to account for region-specific variation in the incidence of confirmed and hospitalized COVID-19 cases.

### 4.2. Implications

Although the incidence of confirmed and hospitalized COVID-19 cases is generally published in the following week, wastewater SARS-CoV-2 RNA indicators can be obtained within one or two days after sampling if viral analyses are conducted promptly. The results of the multi-group regression analyses suggest that wastewater surveillance can provide estimates of the incidence of confirmed and hospitalized COVID-19 cases one to three weeks before the corresponding clinical surveillance data are published. In other words, obtaining wastewater SARS-CoV-2 RNA indicators in near-real-time enables relatively accurate prediction of clinical outcomes published in the following week, while predictions of outcomes published up to three weeks later are possible with somewhat lower accuracy.

The site-specific and transfer-based sequential models further demonstrate the practical feasibility of predicting the incidence of confirmed and hospitalized COVID-19 cases before the corresponding clinical surveillance data are published in the following week, using near-real-time wastewater SARS-CoV-2 RNA indicators. The present study adds empirical evidence supporting the usefulness of site-specific sequential models previously reported in the literature (Alhassan et al., 2026; Joseph-Duran et al., 2022; Li et al., 2023a).

Furthermore, during Wave 3, when sequential model training began, the transfer-based sequential models achieved better prediction performance than the site-specific sequential model (Wave 3 onward) in some regions, although they were not consistently superior across all regions. Thus, transfer-based sequential models may represent a promising alternative for predicting the incidence of confirmed and hospitalized COVID-19 cases. This approach may be particularly useful in regions where wastewater surveillance has recently been implemented, allowing predictions to be attempted even during the initial period when region-specific training data are limited.

Beyond COVID-19, transfer-based sequential models may also have potential applications in predicting cases during emerging infectious disease outbreaks, at least conceptually. Even in regions where an emerging infectious disease has not yet begun to spread, wastewater surveillance could be maintained to monitor relevant pathogens. Relationships between wastewater indicators and case incidence established in other regions could then potentially be transferred to support early detection of infections as an outbreak begins to spread locally. This approach may be particularly useful for infectious diseases with relatively long intervals between infection and symptom onset, for which wastewater surveillance may offer a substantial early detection advantage.

### 4.3. Limitations

This study has several limitations. First, although the epidemic-wave dummy-variable coefficients differed among regions, the underlying reasons for these differences could not be identified. The findings demonstrated the usefulness of wave dummy variables for estimating the incidence of confirmed and hospitalized COVID-19 cases across three regions, but further research is needed to clarify the mechanisms underlying these differences. Second, the conditions under which transfer-based sequential models outperform site-specific sequential models could not be determined. Future analyses involving a larger number of regions with diverse characteristics may help identify settings in which transfer-based sequential models are particularly advantageous. Third, the transfer-based sequential models were evaluated using data from only three prefectures in Japan, and their applicability to other prefectures in Japan and other countries remains uncertain. Fourth, the potential application of transfer-based sequential models to emerging infectious diseases was discussed only conceptually. Their effectiveness in predicting cases of emerging infectious diseases requires separate empirical validation.

## 5. Conclusions

This study evaluated practical models for estimating the incidence of confirmed and hospitalized COVID-19 cases using wastewater surveillance data from three regions in Japan.

First, the models demonstrated high explanatory power for the incidence of confirmed and hospitalized COVID-19 cases, with *R²* values of 0.73–0.82 (RMSE: 0.15–0.19) and 0.56–0.75 (RMSE: 0.13–0.21), respectively. Despite differences in SARS-CoV-2 RNA measurement methods and indicators, the unstandardized regression coefficients for wastewater SARS-CoV-2 RNA indicators were generally similar across regions. Regional and temporal variations could be accounted for by incorporating regression intercepts and epidemic-wave dummy variables. Furthermore, site-specific sequential models enabled practical, near-real-time prediction of the incidence of confirmed and hospitalized COVID-19 cases before the corresponding clinical surveillance data were published in the following week.

Second, we developed transfer-based sequential models that leveraged relationships between wastewater SARS-CoV-2 RNA indicators and the incidence of confirmed and hospitalized COVID-19 cases established in other regions, while incorporating locally estimated wave-specific adjustments. These models enabled prediction in regions where wastewater surveillance was newly implemented. Particularly when region-specific training data were limited, the transfer-based sequential models showed the potential to outperform models based solely on local data, suggesting that they represent a promising alternative for prediction. Conceptually, this approach may also have potential applications during outbreaks of emerging infectious diseases.

## Data Availability

SARS-CoV-2 RNA and PMMoV RNA concentrations in wastewater in Kanagawa Prefecture are available at https://www.pref.kanagawa.jp/docs/h2d/covid19/simulation.html. Other data are available from the corresponding author, upon reasonable request.

## Acknowledgements

The authors would like to thank Ryo Iwamoto (AdvanSentinel Inc.), Hiroki Ando (University of Arizona), Kaori Yamamoto (Osaka Institute of Public Health), and Yukino Yasuda (Osaka Institute of Public Health) for their assistance with this study.

## Author CRediT

Michio Murakami: conceptualization, methodology, formal analysis, visualization, funding acquisition, writing – original draft.

Masaaki Kitajima: conceptualization, funding acquisition, writing - review & editing.

Naomi Sakon: investigation, writing - review & editing.

Higashida Yasuaki: investigation, writing - review & editing.

Atsuko Sakurai: writing - review & editing.

Hiroki Yamaguchi: writing - review & editing.

Ryo Watanabe: conceptualization, writing - review & editing.

Ung-il Chung: conceptualization, writing - review & editing.

Byung-Kwang Yoo: conceptualization, supervision, funding acquisition, writing - review & editing.

## Funding

This study was supported by The Kanagawa University of Human Services, The Nippon Foundation–The University of Osaka Project for Infectious Disease Prevention, and the Japan Agency for Medical Research and Development (AMED) under Grant Number JP223fa627001. The funders had no involvement in the study design, data collection, data analysis, data interpretation, or manuscript preparation.

## AI Statements

The original manuscript was prepared by the authors. During the preparation of this work, the authors used ChatGPT (GPT-5.6 Sol, GPT-6 and GPT-6.2; OpenAI) for English language editing and assistance with R coding. The authors independently reviewed and validated the code and analytical results, critically reviewed and edited the manuscript, and take full responsibility for the content of the published article.

## Declaration of competing interest

We disclose any conflicts of interest in accordance with the ICMJE guidelines.

Michio Murakami reports the following relationships. All support for the present manuscript: The Nippon Foundation–The University of Osaka; payment or honoraria for lectures, presentations, speakers bureaus, manuscript writing or educational events: Japan Institute for Health Security, Igakushinko Ichokai (Public Interest Incorporated Association), and Osaka Institute of Public Health; support for attending meetings and/or travel: Japan Institute for Health Security, The University of Tokyo, and Osaka Institute of Public Health.

Masaaki Kitajima reports the following relationships. All support for the present manuscript: Japan Agency for Medical Research and Development (AMED); other grants or contracts from any entity: Shionogi & Co., Ltd., Shimadzu Corporation, AdvanSentinel Inc., City of Sapporo, WOTA Corp., Japan Science and Technology Agency (JST), Japan Society for the Promotion of Science (JSPS), Japan Ministry of Health Labour and Welfare; royalties or licenses: Shionogi & Co., Ltd.; consulting fees: Nissui Corporation; payment or honoraria for lectures, presentations, speakers bureaus, manuscript writing or educational events: AdvanSentinel Inc., Shionogi & Co., Ltd., Japan Science and Technology Agency (JST), Nissui Corporation, Bio-Rad Laboratories, Inc., Qiagen, Japan Research Community for Science and Technology, and KYORIN Pharmaceutical Co., Ltd.; support for attending meetings and/or travel: Nissui Corporation and Bio-Rad Laboratories, Inc.; patents planned, issued or pending: Shionogi & Co., Ltd.

Naomi Sakon reports research funding from TaKaRa Bio Inc. unrelated to the submitted work; had travel support from the Japan Society on Water Environment for invited lecture; and is an honorarium and had travel support from the Infection Prevention Association for a seminar lecture.

Higashida Yasuaki reports no conflicts of interest.

Atsuko Sakurai reports the following relationships. Other grants or contracts from any entity: Japan Agency for Medical Research and Development (AMED) and Hokkaido Institute of Public Health.

Hiroki Yamaguchi reports the following relationships. Other grants or contracts from any entity: Japan Society for the Promotion of Science (JSPS), Hokkaido Public Health Association, Daido Life Welfare Foundation, and Hokkaido Institute of Public Health.

Ryo Watanabe reports the following relationships. Other grants or contracts from any entity: Japan Society for the Promotion of Science (JSPS).

Ung-il Chung reports no conflicts of interest.

Byung-Kwang Yoo reports the following relationships. All support for the present manuscript: The Kanagawa University of Human Services; other grants or contracts from any entity: Japan Society for the Promotion of Science (JSPS).

## Notes

### Author Declarations

The Ethics Committee of Kanagawa University of Human Services gave ethical approval for this work (approval number: SHI No. 174).

