## Supplementary Materials for "Transferring Wastewater-Based Prediction Models Across Regions: Application to Confirmed and Hospitalized COVID-19 Cases"

### Intercept and wave dummy variables

Let $X$ denote the true amount of virus in wastewater, $X_{obs}$ the indicator obtained using a particular measurement method, and $A$ the proportionality factor associated with that method. Then,

$$X_{obs} = A \times X \Leftrightarrow \log_{10} X_{obs} = \log_{10} X + \log_{10} A$$

Assuming that the relationship between the number of cases $Y$ and the true amount of virus X is expressed as

$$\log_{10} Y = \alpha + \beta \times \log_{10} X + \varepsilon$$

we obtain

$$\log_{10} Y = \alpha - \beta \times \log_{10} A + \beta \times \log_{10} X_{obs} + \varepsilon$$

Thus, differences in SARS-CoV-2 RNA measurement methods and wastewater indicators are reflected in differences in the regression intercept.

Suppose that, for a given wastewater indicator, the number of cases $Y_w$ during epidemic wave $w$ is $B_w$ times that during the reference wave $w(ref)$. Then,

$$Y_w = B_w \times Y_{w(ref)} \Leftrightarrow \log_{10} Y_w = \log_{10} Y_{w(ref)} + \log_{10} B_w$$

Accordingly, in a regression model incorporating an epidemic-wave dummy variable $D_w$,

$$\log_{10} Y = \alpha + \beta \times \log_{10} X + \chi_w \times D_w + \varepsilon$$

$$\chi_w = \log_{10} B_w$$

Therefore, $10^{\chi_w}$ represents the multiplicative difference in the number of cases relative to the reference epidemic wave for the same wastewater indicator.

### Transfer-based sequential model

Predictions using the transfer-based sequential model were generated as follows.

(1) Regression models for the two existing regions

For each region $g$, the following regression model was estimated using data available through week $k$:

$$Y_{g,t} = \alpha_{g,k} + \sum_{l=1}^{3} \beta_{gl,k} \times X_{l,g,t} + \sum_{j} \chi_{gj,k} \times D_{j,t} + \varepsilon_{g,t}$$

For the transfer-based sequential model (Model 2), the regression coefficient for the wastewater indicator from two weeks earlier was fixed to zero.

Here, $Y_{g,t}$ represents the $\log_{10}$-transformed incidence of confirmed or hospitalized COVID-19 cases in region $g$ during week $t$; $X_{l,g,t}$ represents the $\log_{10}$-transformed wastewater SARS-CoV-2 RNA indicator for the $l$th weekly lag; $D_{j,t}$ is a dummy variable indicating epidemic wave $j$; and $k$ denotes the last week of the training dataset.

Wave 2 was used as the reference category for the epidemic-wave dummy variables in the site-specific sequential model (Wave 1 onward), whereas Wave 3 was used as the reference category in the site-specific sequential model (Wave 3 onward). In both models, only epidemic-wave dummy variables that varied within the training dataset were included at each step of sequential estimation.

### (2) Transfer to the third region

Let $a$ and $b$ denote the two existing source regions and $c$ denote the third, target region.

The predictions obtained by applying the wastewater regression coefficients estimated in regions $a$ and $b$ to the wastewater indicators in region $c$ were calculated as follows:

$$P^{a}_{c,t|k} = \sum_{l=1}^{3} \hat{\beta}_{al,k} \times X_{l,c,t}$$

$$P^{b}_{c,t|k} = \sum_{l=1}^{3} \hat{\beta}_{bl,k} \times X_{l,c,t}$$

The mean of these two predictions was then calculated:

$$M_{c,t|k} = \frac{P^{a}_{c,t|k} + P^{b}_{c,t|k}}{2}$$

### (3) Wave-specific level adjustments in the third region

Using data available in the target region $c$ through week $k$, the following regression model was estimated without an intercept:

$$Y_{c,t} - M_{c,t|k} = \sum_{j} A_{j,k} \times D_{j,t} + \varepsilon_{c,t}$$

Here, $A_{j,k}$ represents an adjustment specific to epidemic wave $j$ in the target region $c$, incorporating both the region-specific intercept and differences in outcome levels across epidemic waves (*locally estimated wave-specific adjustments*). These adjustments were re-estimated whenever new data became available.

### (4) Prediction for the following week

The prediction was calculated as

$$\hat{Y}_{c,k+1} = M_{c,k+1|k} + \sum_{j} \hat{A}_{j,k} \times D_{j,k+1}$$

This equation defines the predictions generated by the transfer-based sequential model.

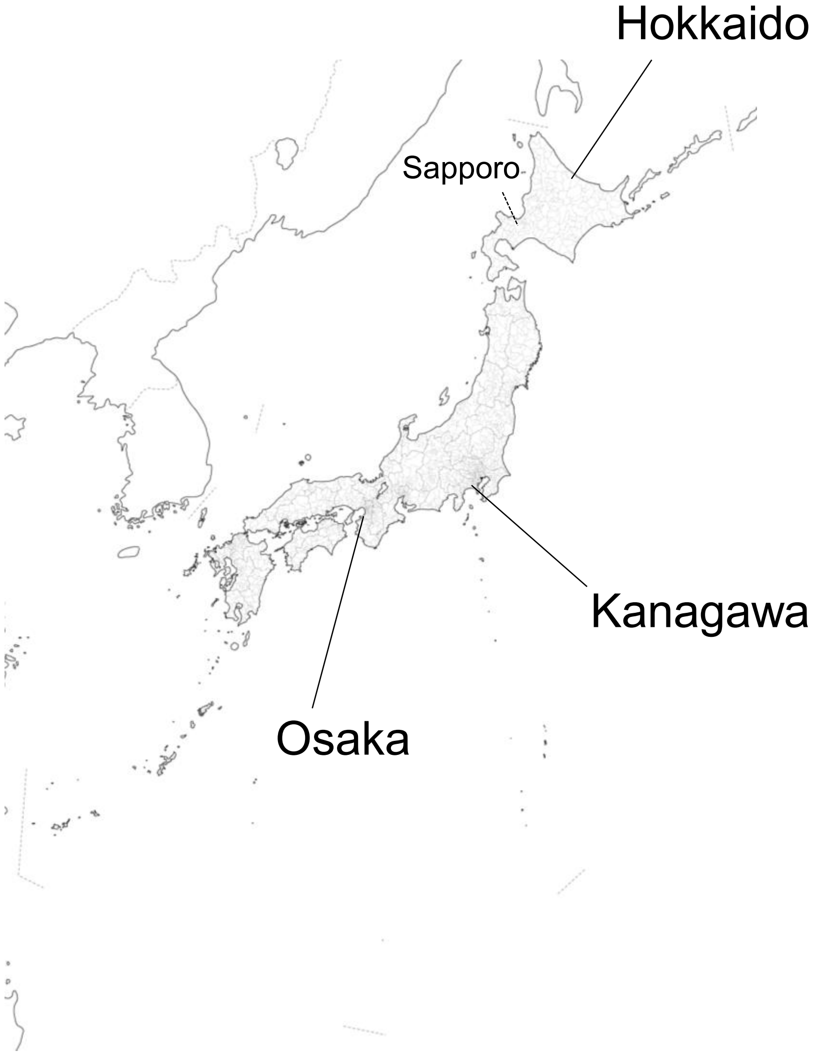


Figure S1. Locations of study areas.

Table S1. Peak weeks and predominant SARS-CoV-2 lineages across six epidemic waves.

| Wave | Period | Hokkaido | | Kanagawa | | Osaka | |
| --- | --- | --- | --- | --- | --- | --- | --- |
| | | Peak week | Predominant lineage | Peak week | Predominant lineage | Peak week | Predominant lineage |
| 1 | 2023-W19–2023-W45 | 2023-W35 | EG.5.1 | 2023-W36 | EG.5.1 | 2023-W30 | XBB.1.16 |
| 2 | 2023-W46–2024-W18 | 2024-W5 | JN.1 | 2024-W5 | JN.1 | 2024-W5 | JN.1 |
| 3 | 2024-W19–2024-W45 | 2024-W34 | KP.3.3 | 2024-W30 | KP.3.3 | 2024-W30 | KP.3.3 |
| 4 | 2024-W46–2025-W22 | 2024-W51 | XEC | 2024-W52 | KP.3 (+ML, MC) | 2025-W5 | XEC |
| 5 | 2025-W23–2026-W1 | 2025-W37 | PQ2.5 | 2025-W34 | NB.1.8.1 (+PQ) | 2025-W37 | NB.1.8.1 |
| 6 | 2026-W2–2026-W13 | 2026-W6 | RC.1 | 2026-W6 | NB.1.8.1 (+PQ, RC, SV, RK) | 2026-W6 | NB.1.8.1 |

Peak weeks were determined based on the weekly incidence of confirmed COVID-19 cases per sentinel site. Predominant lineages were identified using publicly available regional genomic surveillance data. When weekly lineage data were unavailable, the predominant lineage in the calendar month containing the peak week was used.

Table S2. Wastewater SARS-CoV-2 RNA indicators and incidence of confirmed and hospitalized COVID-19 cases. $N$ denotes the number of samples used for viral analysis. Units: SARS-CoV-2 RNA, copies/L (Hokkaido and Osaka); SARS-CoV-2 RNA/PMMoV RNA, dimensionless (Kanagawa); confirmed and hospitalized COVID-19 cases, persons/sentinel health facility/week.

| Year-week | Hokkaido | | | | | Kanagawa | | | | Osaka | | | |
| --- | --- | --- | --- | --- | --- | --- | --- | --- | --- | --- | --- | --- | --- |
| | $N$ | $\log_{10}$ SARS-CoV-2 RNA | $\log_{10}$ confirmed cases (Hokkaido) | $\log_{10}$ confirmed cases (Sapporo) | $\log_{10}$ hospitalized cases | $N$ | $\log_{10}$ SARS-CoV-2 RNA/PMMoV RNA | $\log_{10}$ confirmed cases | $\log_{10}$ hospitalized cases | $N$ | $\log_{10}$ SARS-CoV-2 RNA | $\log_{10}$ confirmed cases | $\log_{10}$ hospitalized cases |
| 2023-15 | 15 | 3.59 | - | - | - | 4 | −3.99 | - | - | 0 | - | - | - |
| 2023-16 | 15 | 3.95 | - | - | - | 4 | −4.20 | - | - | 0 | - | - | - |
| 2023-17 | 15 | 4.01 | - | - | - | 2 | −4.18 | - | - | 1 | 4.55 | - | - |
| 2023-18 | 10 | 3.93 | - | - | - | 0 | - | - | - | 1 | 4.12 | - | - |
| 2023-19 | 15 | 3.94 | 0.64 | 0.48 | - | 4 | −3.28 | 0.37 | - | 1 | 4.60 | 0.26 | - |
| 2023-20 | 15 | 4.22 | 0.74 | 0.54 | - | 4 | −3.63 | 0.52 | - | 1 | 4.21 | 0.37 | - |
| 2023-21 | 15 | 4.42 | 0.76 | 0.62 | - | 4 | −3.37 | 0.53 | - | 1 | 4.53 | 0.44 | - |
| 2023-22 | 15 | 4.48 | 0.83 | 0.75 | - | 4 | −2.97 | 0.64 | - | 1 | 4.37 | 0.52 | - |
| 2023-23 | 15 | 4.53 | 0.81 | 0.77 | - | 4 | −3.14 | 0.70 | - | 1 | 4.73 | 0.64 | - |
| 2023-24 | 15 | 4.62 | 0.76 | 0.83 | - | 4 | −3.40 | 0.77 | - | 1 | 5.09 | 0.67 | - |
| 2023-25 | 15 | 4.47 | 0.72 | 0.72 | - | 4 | −3.26 | 0.78 | - | 1 | 4.79 | 0.72 | - |
| 2023-26 | 15 | 4.76 | 0.78 | 0.78 | - | 4 | −3.35 | 0.80 | - | 1 | 4.64 | 0.77 | - |
| 2023-27 | 15 | 4.43 | 0.83 | 0.83 | - | 4 | −3.20 | 0.87 | - | 1 | 4.81 | 0.90 | - |
| 2023-28 | 15 | 4.46 | 0.94 | 0.94 | - | 4 | −3.00 | 0.91 | - | 1 | 5.00 | 1.02 | - |
| 2023-29 | 15 | 4.69 | 0.95 | 1.00 | - | 4 | −2.96 | 0.98 | - | 1 | 4.94 | 1.13 | - |
| 2023-30 | 15 | 4.68 | 0.95 | 1.02 | - | 4 | −3.19 | 1.08 | - | 1 | 5.49 | 1.17 | - |
| 2023-31 | 15 | 4.65 | 1.01 | 1.09 | - | 4 | −2.68 | 1.06 | - | 1 | 4.68 | 1.14 | - |
| 2023-32 | 15 | 4.65 | 1.05 | 1.06 | - | 2 | −2.61 | 1.05 | - | 1 | 5.03 | 1.05 | - |
| 2023-33 | 15 | 4.78 | 1.29 | 1.31 | - | 2 | −2.77 | 1.18 | - | 1 | 5.06 | 1.08 | - |
| 2023-34 | 15 | 4.78 | 1.28 | 1.29 | - | 4 | −2.74 | 1.25 | - | 1 | 5.23 | 1.09 | - |
| 2023-35 | 15 | 4.78 | 1.31 | 1.35 | - | 4 | −2.58 | 1.31 | - | 1 | 5.05 | 1.16 | - |
| 2023-36 | 15 | 4.67 | 1.26 | 1.29 | - | 4 | −2.44 | 1.33 | - | 1 | 5.04 | 1.17 | - |
| 2023-37 | 15 | 4.49 | 1.17 | 1.24 | - | 4 | −2.66 | 1.28 | - | 1 | 4.73 | 1.13 | - |
| 2023-38 | 15 | 4.62 | 1.01 | 1.05 | - | 2 | −2.80 | 0.99 | - | 1 | 4.94 | 0.94 | - |
| 2023-39 | 15 | 4.35 | 1.02 | 1.07 | 0.68 | 4 | −2.96 | 0.92 | 0.79 | 1 | 4.95 | 0.85 | 0.88 |
| 2023-40 | 5 | 4.35 | 0.91 | 1.01 | 0.55 | 4 | −3.12 | 0.63 | 0.71 | 1 | 4.69 | 0.60 | 0.59 |
| 2023-41 | 5 | 4.15 | 0.82 | 0.82 | 0.61 | 4 | −3.29 | 0.47 | 0.55 | 1 | 4.66 | 0.45 | 0.41 |
| 2023-42 | 5 | 4.64 | 0.83 | 0.86 | 0.74 | 4 | −3.07 | 0.33 | 0.46 | 1 | 4.56 | 0.40 | 0.54 |
| 2023-43 | 5 | 4.19 | 0.85 | 0.80 | 0.74 | 4 | −3.79 | 0.22 | 0.41 | 1 | 4.49 | 0.26 | 0.45 |
| 2023-44 | 5 | 4.35 | 0.81 | 0.81 | 0.73 | 2 | −3.87 | 0.16 | 0.15 | 1 | 4.43 | 0.19 | 0.36 |
| 2023-45 | 5 | 4.32 | 0.77 | 0.73 | 0.74 | 4 | −3.58 | 0.06 | 0.22 | 1 | 4.87 | 0.14 | 0.23 |
| 2023-46 | 5 | 4.18 | 0.78 | 0.62 | 0.67 | 4 | −3.77 | 0.09 | 0.26 | 1 | 4.78 | 0.15 | 0.20 |
| 2023-47 | 5 | 4.23 | 0.82 | 0.68 | 0.68 | 4 | −3.38 | 0.13 | 0.12 | 1 | 4.54 | 0.21 | 0.20 |
| 2023-48 | 5 | 4.33 | 0.83 | 0.72 | 0.71 | 4 | −3.74 | 0.20 | 0.41 | 1 | 4.85 | 0.26 | 0.22 |
| 2023-49 | 5 | 4.26 | 0.89 | 0.78 | 0.92 | 4 | −3.23 | 0.30 | 0.51 | 1 | 4.89 | 0.36 | 0.35 |
| 2023-50 | 5 | 4.26 | 0.97 | 0.83 | 0.82 | 4 | −3.22 | 0.40 | 0.43 | 1 | 4.83 | 0.40 | 0.49 |
| 2023-51 | 5 | 4.61 | 1.03 | 1.01 | 0.87 | 4 | −3.03 | 0.46 | 0.43 | 1 | 4.72 | 0.47 | 0.61 |
| 2023-52 | 5 | 4.61 | 1.09 | 1.07 | 0.81 | 2 | −3.09 | 0.49 | 0.56 | 1 | 4.60 | 0.53 | 0.69 |
| 2024-01 | 5 | 4.87 | 1.02 | 0.98 | 0.68 | 2 | −2.66 | 0.52 | 0.76 | 1 | 4.82 | 0.68 | 0.57 |

| | | | | | | | | | | | | | |
|---|---|---|---|---|---|---|---|---|---|---|---|---|---|
| 2024-02 | 5 | 4.70 | 1.02 | 0.99 | 0.71 | 4 | −2.80 | 0.78 | 0.89 | 1 | 5.05 | 0.79 | 0.85 |
| 2024-03 | 5 | 4.77 | 1.03 | 0.97 | 0.73 | 4 | −2.74 | 0.98 | 0.98 | 1 | 4.98 | 0.90 | 0.92 |
| 2024-04 | 5 | 4.47 | 1.14 | 1.12 | 0.67 | 4 | −2.65 | 1.13 | 0.98 | 1 | 5.24 | 0.95 | 0.91 |
| 2024-05 | 5 | 4.64 | 1.19 | 1.21 | 0.67 | 4 | −2.46 | 1.16 | 0.99 | 1 | 5.27 | 0.97 | 0.99 |
| 2024-06 | 5 | 4.81 | 1.17 | 1.20 | 0.74 | 4 | −2.55 | 1.04 | 1.07 | 1 | 5.09 | 0.91 | 1.01 |
| 2024-07 | 5 | 4.92 | 1.01 | 1.02 | 0.79 | 4 | −2.63 | 0.87 | 0.82 | 1 | 5.15 | 0.80 | 0.89 |
| 2024-08 | 5 | 5.13 | 0.92 | 0.95 | 0.74 | 2 | −2.77 | 0.78 | 0.83 | 1 | 4.80 | 0.70 | 0.85 |
| 2024-09 | 4 | 4.80 | 0.86 | 0.92 | 0.65 | 4 | −2.99 | 0.73 | 0.83 | 1 | 5.48 | 0.68 | 0.85 |
| 2024-10 | 5 | 4.64 | 0.76 | 0.81 | 0.39 | 4 | −2.53 | 0.69 | 0.80 | 1 | 5.47 | 0.64 | 0.69 |
| 2024-11 | 5 | 4.81 | 0.70 | 0.76 | 0.31 | 4 | −2.90 | 0.65 | 0.72 | 1 | 5.04 | 0.59 | 0.75 |
| 2024-12 | 5 | 4.69 | 0.65 | 0.67 | 0.43 | 4 | −3.22 | 0.54 | 0.83 | 1 | 5.09 | 0.56 | 0.68 |
| 2024-13 | 5 | 4.43 | 0.64 | 0.64 | 0.43 | 2 | −2.63 | 0.57 | 0.85 | 1 | 5.20 | 0.56 | 0.77 |
| 2024-14 | 5 | 4.47 | 0.59 | 0.58 | 0.31 | 4 | −3.21 | 0.51 | 0.72 | 1 | 4.74 | 0.51 | 0.69 |
| 2024-15 | 5 | 4.81 | 0.59 | 0.60 | 0.70 | 4 | −3.16 | 0.49 | 0.68 | 1 | 4.59 | 0.47 | 0.59 |
| 2024-16 | 5 | 4.41 | 0.58 | 0.57 | 0.56 | 4 | −3.38 | 0.51 | 0.50 | 1 | 5.00 | 0.51 | 0.43 |
| 2024-17 | 5 | 4.56 | 0.57 | 0.56 | 0.42 | 2 | −3.57 | 0.47 | 0.63 | 1 | 4.74 | 0.43 | 0.63 |
| 2024-18 | 5 | 4.68 | 0.53 | 0.43 | 0.53 | 0 | - | 0.25 | 0.49 | 1 | 4.85 | 0.22 | 0.56 |
| 2024-19 | 5 | 4.93 | 0.59 | 0.55 | 0.55 | 4 | −3.15 | 0.38 | 0.54 | 1 | 4.91 | 0.32 | 0.47 |
| 2024-20 | 5 | 4.82 | 0.72 | 0.70 | 0.58 | 4 | −3.41 | 0.52 | 0.50 | 1 | 4.85 | 0.37 | 0.58 |
| 2024-21 | 5 | 4.86 | 0.68 | 0.69 | 0.60 | 4 | −3.41 | 0.51 | 0.78 | 1 | 5.10 | 0.36 | 0.49 |
| 2024-22 | 5 | 4.88 | 0.73 | 0.75 | 0.55 | 4 | −3.15 | 0.57 | 0.54 | 1 | 4.99 | 0.34 | 0.56 |
| 2024-23 | 5 | 4.77 | 0.82 | 0.77 | 0.56 | 4 | −3.27 | 0.62 | 0.67 | 1 | 4.95 | 0.38 | 0.60 |
| 2024-24 | 5 | 4.86 | 0.80 | 0.76 | 0.55 | 4 | −3.37 | 0.65 | 0.71 | 1 | 4.90 | 0.50 | 0.56 |
| 2024-25 | 5 | 4.94 | 0.69 | 0.63 | 0.45 | 4 | −2.73 | 0.70 | 0.83 | 1 | 5.09 | 0.52 | 0.55 |
| 2024-26 | 5 | 4.89 | 0.69 | 0.75 | 0.48 | 4 | −2.78 | 0.80 | 0.83 | 1 | 5.02 | 0.64 | 0.62 |
| 2024-27 | 5 | 4.95 | 0.70 | 0.74 | 0.52 | 4 | −2.95 | 0.90 | 0.91 | 1 | 5.17 | 0.81 | 0.85 |
| 2024-28 | 5 | 4.86 | 0.68 | 0.71 | 0.64 | 4 | −2.36 | 0.96 | 1.02 | 1 | 4.99 | 0.99 | 1.04 |
| 2024-29 | 5 | 4.66 | 0.73 | 0.73 | 0.42 | 4 | −2.77 | 1.01 | 1.02 | 1 | 5.36 | 1.11 | 1.13 |
| 2024-30 | 5 | 4.92 | 0.77 | 0.79 | 0.30 | 4 | −2.66 | 1.03 | 0.91 | 1 | 5.46 | 1.17 | 1.18 |
| 2024-31 | 5 | 5.27 | 0.85 | 0.92 | 0.39 | 4 | −2.63 | 0.97 | 0.96 | 1 | 5.48 | 1.11 | 1.16 |
| 2024-32 | 5 | 5.18 | 0.89 | 0.96 | 0.65 | 4 | −3.18 | 0.86 | 1.02 | 1 | 5.22 | 0.94 | 1.06 |
| 2024-33 | 5 | 5.11 | 0.98 | 0.95 | 0.71 | 0 | - | 0.71 | 0.90 | 1 | 4.98 | 0.66 | 1.01 |
| 2024-34 | 5 | 5.16 | 1.06 | 1.03 | 0.88 | 4 | −2.46 | 0.77 | 0.93 | 1 | 5.15 | 0.72 | 0.84 |
| 2024-35 | 5 | 5.26 | 0.98 | 0.93 | 0.74 | 4 | −2.85 | 0.76 | 0.92 | 1 | 5.04 | 0.65 | 0.74 |
| 2024-36 | 5 | 5.05 | 0.91 | 0.75 | 0.69 | 4 | −2.99 | 0.80 | 0.97 | 1 | 4.94 | 0.61 | 0.70 |
| 2024-37 | 5 | 4.78 | 0.77 | 0.63 | 0.45 | 4 | −3.25 | 0.73 | 0.89 | 1 | 4.84 | 0.47 | 0.54 |
| 2024-38 | 5 | 4.80 | 0.69 | 0.53 | 0.57 | 4 | −3.46 | 0.62 | 0.66 | 1 | 4.84 | 0.41 | 0.54 |
| 2024-39 | 4 | 4.81 | 0.64 | 0.62 | 0.56 | 4 | −3.01 | 0.56 | 0.66 | 1 | 4.91 | 0.29 | 0.39 |
| 2024-40 | 5 | 4.55 | 0.63 | 0.58 | 0.61 | 4 | −3.14 | 0.50 | 0.68 | 1 | 4.82 | 0.29 | 0.37 |
| 2024-41 | 5 | 4.56 | 0.60 | 0.61 | 0.37 | 4 | −3.22 | 0.39 | 0.62 | 1 | 4.74 | 0.18 | 0.53 |
| 2024-42 | 5 | 4.71 | 0.58 | 0.45 | 0.51 | 4 | −3.28 | 0.22 | 0.54 | 1 | 4.59 | 0.00 | 0.24 |
| 2024-43 | 5 | 4.30 | 0.59 | 0.28 | 0.49 | 4 | −3.45 | 0.16 | 0.43 | 1 | 4.47 | 0.02 | 0.21 |
| 2024-44 | 5 | 4.58 | 0.52 | 0.37 | 0.28 | 4 | −2.96 | 0.11 | 0.38 | 1 | 4.67 | −0.08 | 0.09 |
| 2024-45 | 5 | 4.45 | 0.58 | 0.43 | 0.47 | 4 | −3.27 | 0.09 | 0.44 | 1 | 4.60 | −0.10 | 0.14 |
| 2024-46 | 5 | 4.59 | 0.68 | 0.57 | 0.68 | 4 | −2.92 | 0.17 | 0.46 | 1 | 4.49 | 0.05 | 0.16 |
| 2024-47 | 5 | 4.72 | 0.74 | 0.55 | 0.80 | 4 | −3.09 | 0.13 | 0.30 | 1 | 4.46 | 0.02 | 0.21 |
| 2024-48 | 5 | 4.50 | 0.88 | 0.68 | 0.90 | 4 | −2.96 | 0.27 | 0.61 | 1 | 4.83 | 0.16 | 0.43 |
| 2024-49 | 5 | 4.79 | 0.97 | 0.83 | 0.86 | 4 | −3.25 | 0.35 | 0.68 | 1 | 4.46 | 0.14 | 0.42 |
| 2024-50 | 5 | 4.88 | 1.08 | 0.97 | 0.96 | 4 | −2.84 | 0.47 | 0.75 | 1 | 4.74 | 0.25 | 0.58 |

| | | | | | | | | | | | | | |
|---|---|---|---|---|---|---|---|---|---|---|---|---|---|
| 2024-51 | 5 | 5.16 | 1.16 | 1.07 | 1.07 | 4 | −2.66 | 0.63 | 0.66 | 1 | 4.65 | 0.46 | 0.63 |
| 2024-52 | 5 | 5.32 | 1.23 | 1.18 | 1.09 | 2 | −2.72 | 0.71 | 0.88 | 1 | 5.08 | 0.57 | 0.77 |
| 2025-01 | 0 | - | 1.07 | 0.80 | 0.99 | 0 | - | 0.25 | 0.91 | 0 | - | 0.38 | 0.71 |
| 2025-02 | 5 | 5.27 | 1.02 | 0.96 | 0.92 | 4 | −2.54 | 0.70 | 0.82 | 1 | 4.79 | 0.58 | 0.64 |
| 2025-03 | 5 | 5.29 | 0.82 | 0.73 | 0.75 | 4 | −2.94 | 0.60 | 0.74 | 1 | 4.65 | 0.52 | 0.69 |
| 2025-04 | 5 | 5.13 | 0.82 | 0.89 | 0.66 | 4 | −2.55 | 0.69 | 0.70 | 1 | 4.52 | 0.59 | 0.66 |
| 2025-05 | 5 | 5.22 | 0.80 | 0.89 | 0.54 | 4 | −2.76 | 0.71 | 0.68 | 1 | 4.72 | 0.64 | 0.79 |
| 2025-06 | 5 | 4.64 | 0.89 | 1.07 | 0.52 | 4 | −2.33 | 0.68 | 0.60 | 1 | 5.02 | 0.61 | 0.55 |
| 2025-07 | 5 | 4.96 | 0.79 | 0.89 | 0.55 | 4 | −2.88 | 0.64 | 0.72 | 1 | 5.06 | 0.51 | 0.70 |
| 2025-08 | 5 | 4.84 | 0.77 | 0.91 | 0.56 | 4 | −2.44 | 0.65 | 0.67 | 1 | 4.72 | 0.51 | 0.60 |
| 2025-09 | 5 | 4.81 | 0.72 | 0.75 | 0.42 | 4 | −2.97 | 0.58 | 0.59 | 1 | 5.16 | 0.46 | 0.72 |
| 2025-10 | 5 | 4.78 | 0.66 | 0.63 | 0.38 | 4 | −2.61 | 0.55 | 0.72 | 1 | 5.34 | 0.40 | 0.56 |
| 2025-11 | 5 | 4.85 | 0.62 | 0.50 | 0.35 | 4 | −2.80 | 0.53 | 0.65 | 1 | 4.34 | 0.34 | 0.43 |
| 2025-12 | 5 | 4.64 | 0.53 | 0.47 | 0.40 | 4 | −3.14 | 0.42 | 0.61 | 1 | 4.67 | 0.35 | 0.62 |
| 2025-13 | 5 | 4.67 | 0.46 | 0.38 | 0.23 | 2 | −2.74 | 0.38 | 0.44 | 1 | 5.11 | 0.32 | 0.54 |
| 2025-14 | 5 | 4.67 | 0.34 | 0.27 | 0.29 | 4 | −2.91 | 0.22 | 0.50 | 1 | 4.72 | 0.14 | 0.40 |
| 2025-15 | 5 | 4.72 | 0.38 | 0.22 | 0.17 | 4 | −3.17 | 0.23 | 0.54 | 1 | 4.41 | 0.24 | 0.50 |
| 2025-16 | 5 | 4.54 | 0.26 | 0.08 | 0.14 | 4 | −3.47 | 0.07 | 0.32 | 1 | 4.39 | 0.05 | 0.35 |
| 2025-17 | 5 | 4.28 | 0.25 | 0.06 | −0.11 | 4 | −3.74 | 0.05 | 0.12 | 1 | 4.18 | 0.02 | 0.28 |
| 2025-18 | 5 | 3.46 | 0.21 | 0.08 | 0.17 | 0 | - | −0.11 | 0.35 | 1 | 4.40 | −0.06 | 0.24 |
| 2025-19 | 5 | 4.08 | 0.14 | 0.08 | 0.12 | 2 | −3.51 | −0.20 | 0.24 | 1 | 4.41 | −0.12 | 0.18 |
| 2025-20 | 5 | 4.19 | 0.07 | 0.00 | −0.02 | 4 | −3.76 | −0.14 | 0.26 | 1 | 5.03 | −0.07 | 0.05 |
| 2025-21 | 5 | 3.80 | −0.07 | −0.34 | 0.14 | 4 | −4.06 | −0.08 | 0.43 | 1 | 4.60 | −0.14 | −0.05 |
| 2025-22 | 5 | 3.98 | −0.10 | −0.10 | −0.13 | 4 | −3.66 | −0.04 | 0.34 | 1 | 4.48 | −0.16 | 0.07 |
| 2025-23 | 5 | 4.17 | −0.13 | −0.12 | 0.04 | 4 | −3.47 | 0.03 | 0.37 | 1 | 4.24 | −0.05 | 0.02 |
| 2025-24 | 5 | 3.86 | −0.29 | −0.23 | −0.52 | 4 | −3.83 | 0.02 | 0.07 | 1 | 4.16 | 0.03 | 0.12 |
| 2025-25 | 5 | 3.44 | −0.27 | −0.32 | −0.76 | 4 | −3.68 | 0.03 | 0.15 | 1 | 4.71 | 0.02 | −0.02 |
| 2025-26 | 5 | 3.81 | −0.24 | −0.15 | −0.13 | 4 | −3.81 | 0.24 | 0.34 | 1 | 4.49 | 0.09 | 0.12 |
| 2025-27 | 5 | 3.83 | −0.22 | −0.04 | −0.16 | 4 | −3.16 | 0.39 | 0.37 | 1 | 4.36 | 0.28 | 0.35 |
| 2025-28 | 5 | 3.83 | −0.19 | −0.14 | −0.32 | 4 | −3.33 | 0.50 | 0.48 | 1 | 5.12 | 0.31 | 0.28 |
| 2025-29 | 5 | 3.84 | 0.02 | 0.15 | −0.32 | 4 | −3.40 | 0.60 | 0.77 | 1 | 4.34 | 0.40 | 0.43 |
| 2025-30 | 5 | 4.04 | 0.09 | 0.25 | −0.19 | 4 | −3.07 | 0.72 | 0.75 | 1 | 5.11 | 0.52 | 0.61 |
| 2025-31 | 5 | 4.46 | 0.24 | 0.44 | −0.13 | 4 | −3.09 | 0.86 | 0.83 | 1 | 4.88 | 0.62 | 0.67 |
| 2025-32 | 5 | 4.51 | 0.40 | 0.48 | −0.04 | 2 | −2.86 | 0.85 | 0.92 | 1 | 4.73 | 0.66 | 0.71 |
| 2025-33 | 5 | 4.74 | 0.58 | 0.56 | 0.05 | 0 | - | 0.73 | 0.93 | 1 | 4.78 | 0.53 | 0.67 |
| 2025-34 | 5 | 4.48 | 0.64 | 0.65 | 0.21 | 4 | −3.01 | 0.87 | 0.87 | 1 | 5.04 | 0.77 | 0.72 |
| 2025-35 | 5 | 4.42 | 0.68 | 0.74 | 0.34 | 4 | −3.04 | 0.82 | 0.85 | 1 | 5.02 | 0.75 | 0.66 |
| 2025-36 | 5 | 4.61 | 0.68 | 0.68 | 0.44 | 4 | −3.10 | 0.78 | 0.71 | 1 | 4.74 | 0.76 | 0.67 |
| 2025-37 | 5 | 4.54 | 0.69 | 0.62 | 0.29 | 4 | −3.00 | 0.83 | 0.64 | 1 | 4.79 | 0.83 | 0.69 |
| 2025-38 | 4 | 4.59 | 0.60 | 0.56 | 0.27 | 4 | −3.14 | 0.75 | 0.52 | 1 | 4.74 | 0.70 | 0.60 |
| 2025-39 | 5 | 4.25 | 0.56 | 0.54 | 0.17 | 4 | −3.39 | 0.76 | 0.60 | 1 | 4.60 | 0.59 | 0.56 |
| 2025-40 | 5 | 4.53 | 0.56 | 0.56 | 0.16 | 4 | −3.08 | 0.70 | 0.65 | 1 | 4.65 | 0.51 | 0.65 |
| 2025-41 | 5 | 4.69 | 0.51 | 0.48 | 0.14 | 4 | −3.07 | 0.60 | 0.51 | 1 | 4.16 | 0.41 | 0.41 |
| 2025-42 | 5 | 4.35 | 0.51 | 0.45 | 0.27 | 4 | −3.48 | 0.32 | 0.37 | 1 | 4.39 | 0.22 | 0.37 |
| 2025-43 | 5 | 4.44 | 0.49 | 0.51 | 0.52 | 4 | −3.61 | 0.30 | 0.22 | 1 | 4.62 | 0.11 | 0.21 |
| 2025-44 | 5 | 4.48 | 0.59 | 0.62 | 0.57 | 4 | −3.53 | 0.28 | 0.50 | 1 | 4.16 | 0.11 | 0.19 |
| 2025-45 | 5 | 4.05 | 0.53 | 0.57 | 0.39 | 4 | −3.40 | 0.13 | 0.38 | 1 | 4.21 | 0.05 | 0.35 |
| 2025-46 | 5 | 4.04 | 0.60 | 0.66 | 0.36 | 4 | −3.54 | 0.09 | 0.22 | 1 | 4.11 | −0.02 | 0.24 |
| 2025-47 | 5 | 4.06 | 0.55 | 0.52 | 0.50 | 4 | −3.35 | −0.02 | 0.30 | 1 | 3.94 | 0.00 | 0.21 |

| | | | | | | | | | | | | | |
|---|---|---|---|---|---|---|---|---|---|---|---|---|---|
| 2025-48 | 5 | 4.39 | 0.51 | 0.42 | 0.42 | 4 | −3.58 | −0.07 | 0.20 | 1 | 3.68 | −0.08 | 0.14 |
| 2025-49 | 5 | 4.31 | 0.53 | 0.55 | 0.47 | 4 | −3.83 | −0.10 | 0.15 | 1 | 3.79 | −0.17 | 0.18 |
| 2025-50 | 5 | 4.25 | 0.55 | 0.63 | 0.42 | 4 | −3.81 | −0.12 | 0.54 | 1 | 4.81 | −0.26 | 0.16 |
| 2025-51 | 5 | 4.11 | 0.64 | 0.71 | 0.49 | 4 | −3.93 | −0.13 | 0.37 | 1 | 3.74 | −0.23 | 0.02 |
| 2025-52 | 5 | 4.57 | 0.69 | 0.72 | 0.56 | 2 | −3.99 | −0.04 | 0.24 | 1 | 4.19 | −0.33 | −0.11 |
| 2026-01 | 0 | - | 0.65 | 0.57 | 0.56 | 0 | - | −0.30 | 0.24 | 1 | 4.46 | −0.47 | −0.35 |
| 2026-02 | 5 | 4.46 | 0.72 | 0.66 | 0.60 | 4 | −3.44 | 0.09 | 0.30 | 1 | 4.01 | −0.15 | 0.00 |
| 2026-03 | 5 | 4.74 | 0.69 | 0.51 | 0.55 | 4 | −3.75 | −0.04 | 0.24 | 1 | 4.48 | −0.17 | 0.02 |
| 2026-04 | 5 | 4.66 | 0.78 | 0.67 | 0.63 | 4 | −3.52 | 0.25 | 0.26 | 1 | 4.64 | −0.12 | 0.12 |
| 2026-05 | 5 | 4.66 | 0.88 | 0.74 | 0.57 | 4 | −3.52 | 0.29 | 0.34 | 1 | 4.52 | −0.06 | 0.21 |
| 2026-06 | 4 | 4.45 | 0.91 | 0.79 | 0.55 | 4 | −3.25 | 0.40 | 0.10 | 1 | 4.47 | −0.04 | 0.12 |
| 2026-07 | 5 | 3.91 | 0.79 | 0.73 | 0.56 | 4 | −3.34 | 0.31 | 0.18 | 1 | 3.69 | −0.12 | 0.18 |
| 2026-08 | 5 | 4.45 | 0.66 | 0.59 | 0.39 | 4 | −3.55 | 0.21 | 0.28 | 1 | 4.10 | −0.14 | −0.26 |
| 2026-09 | 5 | 3.93 | 0.49 | 0.37 | 0.56 | 4 | −3.57 | 0.12 | 0.12 | 1 | 4.05 | −0.24 | −0.02 |
| 2026-10 | 5 | 3.93 | 0.43 | 0.38 | 0.41 | 4 | −3.87 | 0.16 | 0.28 | 1 | 3.11 | −0.33 | −0.35 |
| 2026-11 | 5 | 3.84 | 0.23 | 0.15 | 0.34 | 4 | −3.81 | 0.23 | 0.26 | 1 | 3.52 | −0.30 | −0.02 |
| 2026-12 | 5 | 3.57 | 0.14 | −0.03 | 0.25 | 4 | −3.38 | 0.19 | 0.26 | 1 | 3.53 | −0.38 | −0.11 |
| 2026-13 | 5 | 4.01 | 0.06 | −0.04 | 0.24 | 4 | −3.49 | 0.12 | 0.37 | 1 | 4.05 | −0.31 | −0.35 |

Table S3. Unstandardized regression coefficients (95% confidence intervals) for the incidence of confirmed COVID-19 cases (Models S1a–S1b).

| | | Model S1a | | | Model S1b | |
|---|---|---|---|---|---|---|
| | Hokkaido | Kanagawa | Osaka | Hokkaido | Kanagawa | Osaka |
| Intercept | −2.22<br>(−2.73–−1.71) [b] | 2.81<br>(2.52–3.10) [c] | −3.78<br>(−4.43–−3.13) [a] | −1.85<br>(−2.42–−1.27) [b] | 2.45<br>(2.11–2.79) [c] | −3.51<br>(−4.24–−2.78) [a] |
| Wastewater SARS-CoV-2 RNA indicator (1-week prior) | 0.42<br>(0.27–0.56) | 0.46<br>(0.34–0.58) | 0.39<br>(0.27–0.51) | - | - | - |
| Wastewater SARS-CoV-2 RNA indicator (2-week prior) | 0.19<br>(0.03–0.36) | 0.26<br>(0.13–0.38) | 0.29<br>(0.17–0.42) | 0.45<br>(0.29–0.60) | 0.49<br>(0.36–0.63) | 0.39<br>(0.26–0.52) |
| Wastewater SARS-CoV-2 RNA indicator (3-week prior) | 0.06<br>(−0.08–0.21) | 0.01<br>(−0.11–0.13) | 0.20<br>(0.08–0.32) | 0.15<br>(−0.03–0.33) | 0.17<br>(0.02–0.32) | 0.21<br>(0.08–0.35) |
| Wastewater SARS-CoV-2 RNA indicator (4-week prior) | - | - | - | −0.01<br>(−0.16–0.15) [a,b] | −0.06<br>(−0.19–0.08) [a] | 0.22<br>(0.08–0.35) [b] |
| Wave 1 | 0.14<br>(0.04–0.25) | 0.26<br>(0.16–0.36) | 0.33<br>(0.21–0.44) | 0.14<br>(0.02–0.25) | 0.25<br>(0.13–0.37) | 0.31<br>(0.18–0.43) |
| Wave 3 | −0.30<br>(−0.41–−0.20) [a] | 0.06<br>(−0.04–0.16) [b] | −0.10<br>(−0.21–0.01) [b] | −0.28<br>(−0.40–−0.17) [a] | 0.06<br>(−0.06–0.18) [b] | −0.11<br>(−0.23–0.01) [a, b] |
| Wave 4 | −0.32<br>(−0.42–−0.22) [a] | −0.27<br>(−0.37–−0.17) [a, b] | −0.10<br>(−0.21–0.02) [b] | −0.32<br>(−0.44–−0.21) [a] | −0.29<br>(−0.40–−0.17) [a, b] | −0.12<br>(−0.24–0.01) [b] |
| Wave 5 | −0.24<br>(−0.35–−0.14) [a] | 0.03<br>(−0.07–0.14) [b] | 0.07<br>(−0.05–0.19) [b] | −0.27<br>(−0.38–−0.15) [a] | −0.01<br>(−0.13–0.11) [b] | 0.03<br>(−0.11–0.16) [b] |
| Wave 6 | −0.10<br>(−0.23–0.03) | 0.01<br>(−0.12–0.15) | −0.01<br>(−0.19–0.17) | −0.16<br>(−0.30–−0.01) | −0.04<br>(−0.20–0.13) | −0.12<br>(−0.31–0.07) |
| $R^2$ | 0.68<br>(0.60–0.78) | 0.73<br>(0.67–0.80) | 0.74<br>(0.69–0.81) | 0.61<br>(0.52–0.72) | 0.63<br>(0.54–0.72) | 0.68<br>(0.62–0.77) |
| Adjusted $R^2$ | 0.66 | 0.72 | 0.72 | 0.59 | 0.60 | 0.67 |

[a-c] Different letters indicate statistically significant differences between regions within each model after Bonferroni correction ($P < 0.05/3$).

Table S4. Unstandardized regression coefficients (95% confidence intervals) for the incidence of hospitalized COVID-19 cases (Models S1a–S1b).

| | | Model S1a | | | Model S1b | |
|---|---|---|---|---|---|---|
| | Hokkaido | Kanagawa | Osaka | Hokkaido | Kanagawa | Osaka |
| Intercept | −1.33<br>(−1.97–−0.69) [b] | 2.24<br>(1.99–2.48) [c] | −2.95<br>(−3.58–−2.32) [a] | −1.02<br>(−1.74–−0.31) [b] | 2.09<br>(1.82–2.37) [c] | −2.85<br>(−3.53–−2.17) [a] |
| Wastewater SARS-CoV-2 RNA indicator (1-week prior) | 0.39<br>(0.22–0.56) | 0.25<br>(0.15–0.34) | 0.28<br>(0.16–0.39) | - | - | - |
| Wastewater SARS-CoV-2 RNA indicator (2-week prior) | −0.00<br>(−0.20–0.20) | 0.20<br>(0.10–0.30) | 0.25<br>(0.13–0.37) | 0.23<br>(0.04–0.42) | 0.31<br>(0.21–0.42) | 0.33<br>(0.21–0.44) |
| Wastewater SARS-CoV-2 RNA indicator (3-week prior) | 0.04<br>(−0.14–0.22) | 0.06<br>(−0.04–0.16) | 0.20<br>(0.09–0.32) | 0.11<br>(−0.10–0.33) | 0.15<br>(0.04–0.26) | 0.19<br>(0.06–0.31) |
| Wastewater SARS-CoV-2 RNA indicator (4-week prior) | - | - | - | 0.02<br>(−0.17–0.21) | 0.00<br>(−0.10–0.11) | 0.20<br>(0.07–0.32) |
| Wave 1 | 0.13<br>(−0.05–0.32) [b] | −0.15<br>(−0.27–−0.03) [a] | −0.00<br>(−0.16–0.15) [a, b] | 0.10<br>(−0.10–0.30) [b] | −0.22<br>(−0.35–−0.09) [a] | −0.05<br>(−0.22–0.11) [a, b] |
| Wave 3 | −0.21<br>(−0.34–−0.09) [a] | 0.08<br>(0.01–0.16) [b] | −0.05<br>(−0.15–0.05) [a, b] | −0.20<br>(−0.34–−0.06) [a] | 0.08<br>(−0.00–0.16) [b] | −0.06<br>(−0.17–0.04) [a, b] |
| Wave 4 | −0.19<br>(−0.31–−0.07) | −0.15<br>(−0.22–−0.07) | −0.02<br>(−0.13–0.08) | −0.20<br>(−0.33–−0.07) | −0.16<br>(−0.24–−0.08) | −0.03<br>(−0.14–0.07) |
| Wave 5 | −0.33<br>(−0.45–−0.20) [a] | −0.02<br>(−0.10–0.06) [b] | 0.01<br>(−0.10–0.12) [b] | −0.35<br>(−0.48–−0.21) [a] | −0.04<br>(−0.13–0.04) [b] | −0.02<br>(−0.13–0.10) [b] |
| Wave 6 | −0.03<br>(−0.19–0.12) | −0.14<br>(−0.25–−0.04) | −0.07<br>(−0.24–0.09) | −0.09<br>(−0.25–0.08) | −0.16<br>(−0.28–−0.05) | −0.14<br>(−0.31–0.03) |
| $R^2$ | 0.50<br>(0.40–0.63) | 0.71<br>(0.66–0.78) | 0.69<br>(0.63–0.78) | 0.43<br>(0.31–0.58) | 0.65<br>(0.60–0.74) | 0.66<br>(0.60–0.75) |
| Adjusted $R^2$ | 0.47 | 0.69 | 0.67 | 0.39 | 0.63 | 0.64 |

[a-b] Different letters indicate statistically significant differences between regions within each model after Bonferroni correction ($P < 0.05/3$).

Table S5. Unstandardized regression coefficients (95% confidence intervals) for the incidence of confirmed COVID-19 cases (Models S2–S4).

| | Model S2 | | | Model S3 | | | Model S4 | | |
|---|---|---|---|---|---|---|---|---|---|
| | Hokkaido | Kanagawa | Osaka | Hokkaido | Kanagawa | Osaka | Sapporo | Kanagawa | Osaka |
| Intercept | −2.52<br>(−2.99–−2.05) [b] | 3.19<br>(2.94–3.44) [c] | −4.09<br>(−4.69–−3.49)[a] | −2.24<br>(−2.68–−1.81) [b] | 2.85<br>(2.63–3.08) [c] | −3.87<br>(−4.48–−3.26) [a] | −2.85<br>(−3.32–−2.38) [b] | 3.12<br>(2.88–3.36) [c] | −4.09<br>(−4.68–−3.49) [a] |
| Wastewater SARS-CoV-2 RNA indicator (same week) | 0.35<br>(0.22–0.48) | 0.43<br>(0.33–0.52) | 0.35<br>(0.24–0.46) | 0.33<br>(0.21–0.45) | 0.42<br>(0.34–0.51) | 0.33<br>(0.22–0.44) | 0.40<br>(0.27–0.54) | 0.42<br>(0.32–0.52) | 0.35<br>(0.24–0.46) |
| Wastewater SARS-CoV-2 RNA indicator (1-week prior) | 0.22<br>(0.07–0.37) | 0.26<br>(0.15–0.37) | 0.31<br>(0.20–0.42) | 0.20<br>(0.07–0.34) | 0.25<br>(0.16–0.34) | 0.29<br>(0.18–0.40) | 0.19<br>(0.04–0.34) | 0.27<br>(0.16–0.37) | 0.31<br>(0.19–0.42) |
| Wastewater SARS-CoV-2 RNA indicator (2-week prior) | 0.16<br>(0.03–0.30) | 0.17<br>(0.07–0.27) | 0.28<br>(0.17–0.39) | 0.15<br>(0.02–0.27) | 0.13<br>(0.04–0.21) | 0.27<br>(0.16–0.38) | 0.21<br>(0.07–0.34) | 0.15<br>(0.05–0.24) | 0.29<br>(0.18–0.40) |
| Wave 1 | 0.15<br>(0.06–0.24)[a] | 0.25<br>(0.17–0.34)[a, b] | 0.34<br>(0.23–0.44)[b] | 0.32<br>(0.21–0.43) [b] | 0.07<br>(−0.02–0.16) [a] | 0.23<br>(0.09–0.36) [a, b] | 0.18<br>(0.09–0.28) | 0.26<br>(0.18–0.34) | 0.34<br>(0.23–0.44) |
| Wave 3 | −0.31<br>(−0.41–−0.21) [a] | 0.05<br>(−0.04–0.13) [b] | −0.09<br>(−0.19–0.02) [b] | −0.12<br>(−0.24–−0.01) | −0.14<br>(−0.23–−0.05) | −0.19<br>(−0.32–−0.06) | −0.35<br>(−0.44–−0.25) [a] | 0.06<br>(−0.03–0.14) [b] | −0.09<br>(−0.19–0.02) [b] |
| Wave 4 | −0.31<br>(−0.40–−0.22) [a] | −0.26<br>(−0.34–−0.18) [a] | −0.07<br>(−0.18–0.03) [b] | −0.29<br>(−0.37–−0.20) [b] | −0.27<br>(−0.34–−0.20) [b] | −0.10<br>(−0.20–0.01) [a] | −0.36<br>(−0.46–−0.27) [a] | −0.26<br>(−0.34–−0.18) [a] | −0.08<br>(−0.18–0.03) [b] |
| Wave 5 | −0.22<br>(−0.32–−0.13) [a] | 0.09<br>(0.01–0.18) [b] | 0.12<br>(0.00–0.23) [b] | −0.11<br>(−0.21–−0.01) | −0.08<br>(−0.17–0.01) | 0.01<br>(−0.13–0.15) | −0.15<br>(−0.25–−0.05) [a] | 0.08<br>(−0.01–0.16) [b] | 0.12<br>(0.00–0.23) [b] |
| Wave 6 | −0.04<br>(−0.17–0.08) | 0.06<br>(−0.06–0.17) | 0.08<br>(−0.09–0.25) | −0.09<br>(−0.20–0.03) | 0.07<br>(−0.03–0.17) | 0.04<br>(−0.13–0.21) | −0.10<br>(−0.23–0.02) | 0.05<br>(−0.06–0.16) | 0.08<br>(−0.09–0.24) |
| Temperature (same week) [per 10 °C] | - | - | - | −0.10<br>(−0.14–−0.06) [a] | 0.15<br>(0.10–0.19) [b] | 0.07<br>(0.01–0.13) [b] | - | - | - |
| $R^2$ | 0.73 | 0.82 | 0.77 | 0.77<br>(0.71–0.84) | 0.86<br>(0.83–0.90) | 0.78<br>(0.75–0.84) | 0.74<br>(0.68–0.81) | 0.82<br>(0.77–0.87) | 0.77<br>(0.74–0.83) |
| Adjusted $R^2$ | - | - | - | 0.75 | 0.85 | 0.77 | 0.73 | 0.81 | 0.76 |

[a-c] Different letters indicate statistically significant differences between regions within each model after Bonferroni correction ($P < 0.05/3$).

Table S6. Unstandardized regression coefficients (95% confidence intervals) for the incidence of hospitalized COVID-19 cases (Models S2–S3).

| | Model S2 | | | Model S3 | | |
|---|---|---|---|---|---|---|
| | Hokkaido | Kanagawa | Osaka | Hokkaido | Kanagawa | Osaka |
| Intercept | −1.61<br>(−2.20–−1.01) [b] | 2.37<br>(2.15–2.60) [c] | −3.06<br>(−3.67–−2.46) [a] | −0.94<br>(−1.46–−0.41) [b] | 2.26<br>(2.03–2.48) [c] | −3.10<br>(−3.71–−2.48) [a] |
| Wastewater SARS-CoV-2 RNA indicator (same week) | 0.34<br>(0.18–0.50) | 0.23<br>(0.14–0.32) | 0.26<br>(0.15–0.37) | 0.29<br>(0.16–0.43) | 0.23<br>(0.15–0.32) | 0.26<br>(0.16–0.37) |
| Wastewater SARS-CoV-2 RNA indicator (1-week prior) | 0.20<br>(0.01–0.38) | 0.17<br>(0.08–0.27) | 0.22<br>(0.10–0.33) | 0.15<br>(−0.00–0.31) | 0.17<br>(0.08–0.26) | 0.22<br>(0.10–0.33) |
| Wastewater SARS-CoV-2 RNA indicator (2-week prior) | −0.05<br>(−0.22–0.12) [a] | 0.15<br>(0.06–0.24) [a, b] | 0.27<br>(0.16–0.38) [b] | −0.09<br>(−0.23–0.05) [a] | 0.14<br>(0.06–0.23) [b] | 0.28<br>(0.17–0.39) [b] |
| Wave 1 | 0.17<br>(−0.01–0.35) | −0.08<br>(−0.19–0.03) | 0.04<br>(−0.12–0.19) | 0.34<br>(0.18–0.49) [b] | −0.14<br>(−0.25–−0.03) [a] | 0.05<br>(−0.11–0.21) [a] |
| Wave 3 | −0.22<br>(−0.34–−0.10) [a] | 0.07<br>(0.00–0.14) [b] | −0.04<br>(−0.13–0.06) [a, b] | 0.11<br>(−0.02–0.25) | −0.01<br>(−0.09–0.08) | −0.02<br>(−0.15–0.11) |
| Wave 4 | −0.19<br>(−0.30–−0.07) | −0.14<br>(−0.21–−0.07) | −0.01<br>(−0.11–0.09) | −0.14<br>(−0.23–−0.04) | −0.14<br>(−0.21–−0.07) | −0.01<br>(−0.11–0.09) |
| Wave 5 | −0.31<br>(−0.43–−0.19) [a] | 0.00<br>(−0.07–0.08) [b] | 0.04<br>(−0.07–0.14) [b] | −0.12<br>(−0.23–−0.01) | −0.07<br>(−0.15–0.01) | 0.06<br>(−0.08–0.19) |
| Wave 6 | 0.02<br>(−0.13–0.17) | −0.14<br>(−0.24–−0.04) | −0.03<br>(−0.19–0.14) | −0.07<br>(−0.20–0.06) | −0.13<br>(−0.22–−0.03) | −0.02<br>(−0.18–0.14) |
| Temperature (same week) [per 10 °C] | - | - | - | −0.18<br>(−0.23–−0.13) [a] | 0.07<br>(0.02–0.11) [b] | −0.01<br>(−0.07–0.04) [b] |
| $R^2$ | 0.56 | 0.75 | 0.71 | 0.69<br>(0.61–0.79) | 0.77<br>(0.73–0.84) | 0.71<br>(0.67–0.80) |
| Adjusted $R^2$ | - | - | - | 0.67 | 0.75 | 0.69 |

[a-c] Different letters indicate statistically significant differences between regions within each model after Bonferroni correction ($P < 0.05/3$).
